# Digital rhythm-based home intervention after acquired brain injury: A randomized controlled trial

**DOI:** 10.64898/2026.12.11.26370232

**Authors:** Alina S. Löser, Hannah E. Zielke, Martje J. Rahlf, Simone Dalla Bella, Peter E. Keller, Arno Villringer, Hellmuth Obrig, Annerose Engel

**Affiliations:** Max Planck Institute for Human Cognitive and Brain Sciences, Department of Neurology, Leipzig, Germany; Clinic for Cognitive Neurology, University Hospital Leipzig, Leipzig, Germany; International Laboratory for Brain, Music and Sound Research (BRAMS), Montreal, Quebec, Canada; Department of Psychology, University of Montreal, Montreal, Quebec, Canada; Centre for Research on Brain, Language and Music (CRBLM), Montreal, Quebec, Canada; Department of Cognitive Psychology, VIZJA University, Warsaw, Poland; Center for Music in the Brain, Department of Clinical Medicine, Aarhus University, Aarhus, Denmark; The MARCS Institute for Brain, Behaviour & Development, Western Sydney University, Sydney, NSW, Australia

**Keywords:** Executive functions, Sensorimotor synchronization, Cognitive rehabilitation, Serious games, Lesion network mapping, Feasibility

## Abstract

Music- and rhythm-based interventions show promise for neuropsychological rehabilitation, but evidence for robust cognitive benefits in people with acquired brain injury remains limited. Here we investigate the effects of a digital rhythm-based home intervention on rhythmic abilities and executive functions. Beyond feasibility and efficacy, we additionally target potential moderators of intervention success.

In this randomized waitlist-controlled trial, 66 individuals with chronic acquired brain injury and cognitive impairment (age range 26–78 years; 25 women) were allocated to an immediate intervention (*n* = 34) or a waitlist control group (*n* = 32). The intervention consisted of a 4-week, self-administered programme using the Rhythm Workers app, with five 20–30-min sessions per week, allowing flexibility in session duration. Rhythmic abilities and executive functions were assessed before and after the intervention and at 3-month follow-up. Randomized intervention effects were examined using intention-to-treat linear mixed-effects models. Pooled longitudinal analyses combining pre-training, post-training and follow-up data from both groups (*n* = 65) examined immediate and longer-term changes following the intervention.

Participants completed a mean total session time of 532 min, within the prespecified target range of 400–600 min and reported high intervention acceptability. Only three participants discontinued the study. The intervention significantly improved paced tapping synchronization consistency compared with the waiting period [*b* = 0.45, SE = 0.16, 95% CI (0.12, 0.78), Holm-adjusted *P* = .023, *d*_ppc2_ = 0.37]. Moreover, pooled longitudinal analyses revealed improvements in executive control as assessed by the experimental Attention Network Test, alongside improvements in rhythm production measures (rhythmic stability). These effects were significant at post-training and remained significant at 3-month follow-up (all Holm-adjusted *P* ≤ .003). No significant intervention effects were observed in established neuropsychological measures of inhibitory control, cognitive flexibility or working memory. Regarding moderators of the training-effect, exploratory analyses suggest that greater training duration yields larger improvements in synchronization consistency (Holm-adjusted *P* = .011). Regarding lesion site, larger damage to the dorsal attention network was associated with larger improvements in executive control at post-intervention and follow-up (Holm-adjusted *P* = .002 and .041).

We conclude that the brief, self-administered rhythm-based home intervention is feasible and improves sensorimotor synchronization in individuals with chronic acquired brain injury. Although longitudinal improvements in executive control were observed, evidence for clinically meaningful cognitive improvement remains preliminary and requires confirmation in actively controlled trials.

## Introduction

Deficits in executive functions are very common sequelae of acquired brain injury, resulting from stroke, traumatic brain injury or other central nervous system diseases.^1^ Symptoms include distractibility, impulsiveness and difficulties with prospective memory, planning, problem-solving and emotion or behaviour regulation. These deficits diminish quality of life for both affected individuals and their families, as they are linked to reduced self-awareness,^2^ maladaptive coping strategies,^3^ decreased functional independence^4^ and reduced prospects of returning to work.^5^

Treatments for executive function deficits include metacognitive strategy training, reasoning and problem-solving training as well as group interventions.^6^ Notably, recent guidelines recommend music therapy after traumatic brain injury with Level A evidence.^7^ This was based on a randomized controlled trial showing that a 3-month structured music therapy programme enhanced executive functioning, even 3 months post-intervention.^8^ Associated neuroplastic changes included increases in prefrontal grey matter volume,^8^ white matter quantitative anisotropy^9^ and resting-state functional connectivity,^10^ which all correlated with executive improvements. Other studies report cognitive benefits of Neurologic Music Therapy^11^ in traumatic brain injury,^12^ acquired brain injury,^13,14^ chronic stroke^15^ and psychotic disorders.^16^ However, a recent randomized trial found no additional benefit of music-based group exercise for cognition, activities of daily living or mood over standard exercise after acquired brain injury.^17^ Overall, the evidence for music-based interventions remains methodologically limited, warranting rigorous controlled trials before broader clinical implementation. ^18^

While melodic, harmonic and rhythmic structure define music, it is rhythm-based training that appears particularly promising for enhancing executive functioning.^19-21^ Why that is the case in not completely clear. Cross-sectional studies have demonstrated associations between rhythmic abilities and inhibitory control, cognitive flexibility and working memory in neurotypical individuals^22-25^ and in children and adults with attention-deficit/hyperactivity disorder (ADHD).^26^ Recently, we showed that inhibitory control and working memory predicted rhythm production abilities in people with acquired brain injury.^27^ Rhythm production and executive functioning may rely on shared higher-order processes, including predictive coding, error correction and conflict monitoring. However, whether improvements in rhythmic abilities causally contribute to gains in executive functioning remains unclear.

Music- and rhythm-based interventions after acquired brain injury have generally required professional guidance in individual or group settings. Given barriers to access and resources, digital approaches have been advocated for, as in other areas of neurorehabilitation.^28^ In this study, we employ Rhythm Workers, a digital rhythm-training, tablet-based app, which has been tested in healthy young adults,^29^ individuals with Parkinson’s disease^30,31^ and children with neurodevelopmental disorders.^32-34^ These studies showed good feasibility and improvements in rhythmic abilities after several weeks of training, with preliminary evidence of improvements in executive functioning, particularly interference control as assessed by the Flanker task.

To investigate whether these findings extend to people with acquired brain injury, we conducted a randomized waitlist-controlled trial examining the effects of 4-week self-administered rhythm-based home training on rhythmic abilities and executive functions in individuals with attentional and executive deficits. We hypothesized greater improvements than during waiting, maintained at 3-month follow-up. Secondary aims were to assess adherence, acceptability and patient-reported functional changes. Exploratory analyses examined how demographic, clinical, training-related and lesion-related characteristics modulate individual response to the intervention.

## Materials and methods

### Participant recruitment and eligibility

The study was conducted according to the Declaration of Helsinki and was approved by the Ethics Committee at the Medical Faculty of Leipzig University (Ethics code: 151/24-ek, 28 May 2024). The study was registered at German Clinical Trials Register on 22 January 2025 (https://drks.de/search/en/trial/DRKS00035941). Participants were recruited between January 2025 and February 2026 via the Clinic for Cognitive Neurology (University Hospital Leipzig), advertisement on websites, flyers sent to rehabilitation clinics, outpatient neurologists, neuropsychologists and self-help groups. Eligibility was screened using hospital records, telephone and face-to-face interviews. The inclusion criteria were: (i) between 18 and 80 years of age, (ii) acquired brain injury with a structural deficit confirmed by a medical report, (iii) ≥3 months since disease onset, (iv) cognitive deficits in executive functions or attention (objectifiable or subjectively reported), (v) willingness and ability to participate and (vi) complete informed consent form. The exclusion criteria included: (i) motor, hearing or comprehension deficits preventing participation (e.g. severe aphasia or impairment in both arms/hands), (ii) severe psychiatric disorder, (iii) alcohol / drug abuse, (iv) evidence for media addiction, (v) professional musicians, (vi) pregnancy or planned pregnancy, breastfeeding women and (vii) intensive neuropsychological therapy over the last 3 months (i.e. inpatient or day-clinic). Data collection took place at the University Hospital Leipzig between February 2025 and July 2026. Participants received reimbursement of €13 per hour.

### Study design and randomization

The randomized waitlist-controlled trial comprised an immediate intervention group (IG) and a waitlist control group (WCG). Randomization was stratified by aetiology (vascular, traumatic brain injury, tumour or other) using variable block sizes of two, four and six to reduce allocation predictability. An independent researcher generated the computer-randomized allocation sequence. The enrolling researcher had access to the sequence but did not consult upcoming allocations before assignment. The waitlist design and the nature of the intervention precluded blinding participants and study staff to allocation. After randomization and baseline assessment (T1), the IG underwent 4 weeks of home training while the WCG waited 4 weeks. Both groups continued to receive usual care within the German healthcare system. Both groups then completed a second assessment (T2). After that, the WCG received the same intervention and completed a post-training assessment (T3). Both groups underwent a follow-up assessment 3 months after their respective training periods (IG: T3; WCG: T4). Study staff guided the assessments, each lasting approximately 90 minutes. The study design was informed by the clinical experience of neuropsychologists and neurologists within the research team. Patients or members of the public were not directly involved in the design, execution, reporting or dissemination of the study.

### Intervention

Participants were instructed to train independently at home for 4 weeks, five times weekly for 20–30 minutes (target: 400–600 minutes). They received a tablet (Samsung Galaxy Tab A9, 8.7’’, Android 14, model SM-X110) with the Rhythm Workers app, headphones and a charger. Verbal and written instructions on app use were provided, along with contact details for email or telephone support. Weekly study-team calls monitored adherence and addressed technical or training-related problems. Harm was not systematically assessed using predefined criteria, but participants could report problems or adverse effects during calls or through an open-ended post-intervention questionnaire item. We used the Rhythm Workers app,^29^ a serious game designed by the Dalla Bella lab to train perceptual and sensorimotor rhythmic skills (for training interface see Supplementary Fig. 1). The first prototype of the app was developed in 2018^29^, followed by a more recent version^32^ developed in collaboration with the start-up BeatHealth. Participants tapped the tablet screen with a finger as accurately as possible in synchrony with musical beats. Performance depended on tapping accuracy and variability relative to the beat, with immediate feedback. The goal of the game was to construct buildings, with more accurate synchronization resulting in faster building progress, higher scores and progression to higher difficulty levels. The game included 32 levels, each based on a different musical excerpt. Each level consisted of two repetitions: an initial practice trial without visual distractors and a second trial including moving visual targets. In the second trial, participants had to tap the targets in synchrony with the beat to eliminate them. After completing the 32 levels, participants could access a ‘Hard Mode’, in which difficulty was increased by introducing silent intervals of two to seven beats within the musical excerpts. During these intervals, participants had to continue tapping in time without auditory beat cues. A demonstration video of the app is available in the Edmond research data repository (https://doi.org/10.17617/3.OSSDMN).

### Measures

#### Screening measures

Screening measures included demographic information on age, gender, educational attainment and handedness. Premorbid handedness was assessed using a revised version of the Edinburgh Handedness Inventory.^35^ Clinical information included aetiology of the acquired brain injury, time since injury and current weekly treatment hours (i.e. occupational therapy, speech therapy, physiotherapy, neuropsychology, psychotherapy). In addition, musical sophistication was assessed using the Goldsmiths Musical Sophistication Index (Gold-MSI)^36^ and video gaming history was assessed on a five-point Likert scale.

#### Primary outcome

Primary outcomes assessing executive functions and rhythmic abilities were measured at all assessment time points.

##### Measures of executive functions

For **executive control**, we used a computerized version of the Attention Network Test (ANT).^37^ Participants had to identify the direction of a centrally presented arrow flanked by neutral (lines), congruent (arrows in the same direction) or incongruent (arrows of opposite direction) stimuli. In addition, the task included four cue conditions (no cue, centre cue, double cue, spatial cue) that preceded the presentation of the stimuli and could indicate the location of the upcoming target stimuli. Due to the reduced performance capacity of our participants, we reduced the protocol to one practice block (24 trials) and two experimental blocks (96 trials each). The conflict effect measures the processing of conflicting visual information (i.e. the influence of incongruent flankers on the processing of a target stimulus). We calculated a previously described proportional score^38,39^ for the conflict effect using the reaction time (RT) of only correct trials [(Mean RT_incongruent_ − Mean RT_congruent_) / Mean RT_congruent_]. Lower scores indicate better executive control.

For **inhibitory control**, we used a Simon task implemented as the incompatibility test of the software package Test of Attentional Performance (TAP; version 2.3).^40^ This task assessed interference tendency through stimulus–response incompatibility. Participants viewed white arrows on a black screen, appearing in either the left or right visual field. They were asked to press a key corresponding to the arrow’s direction, irrespective of its visual field location (30 compatible and 30 incompatible trials). A proportional score of the incompatibility effect was calculated according to the formula [(Median RT_incompatible_ − Median RT_compatible_) / Median RT_compatible_]. Lower scores indicate better inhibitory control.

For **cognitive flexibility**, we used the Trail Making Test (TMT)^41^ in a modified paper-pencil version.^42^ In TMT-A, the participants connected the numbers 1 to 25 (arranged in a pseudorandomized manner) in ascending order as quickly as possible. In TMT-B, they connected the numbers 1 to 13 and the letters A to L alternately in ascending order as quickly as possible. Using the absolute processing times, a previously described index for cognitive flexibility^43^ was calculated according to the formula [(B − A)/A]. Lower scores indicate lower switching costs and thus better cognitive flexibility.

For **working memory**, we used the digit and block span backwards tasks (sum score) from the Wechsler Memory Scale-Revised (WMS-R; German Version).^44^ Participants were asked to recall sequences of digits and blocks of increasing length in reverse order. Higher scores indicate better working memory performance.

##### Measures of rhythmic abilities

Four subtests from the Battery for the Assessment of Auditory Sensorimotor and Timing Abilities (BAASTA) were administered.^45^ We used the tablet-based version (v1.0.1),^46^ implemented on a Samsung Galaxy Tab A (8.0’’, Android 11, model SM-T290). Auditory stimuli were presented via headphones (Sennheiser HD280 pro). In sensorimotor tasks, participants tapped with the index finger of the preferred hand on the tablet, which was not necessarily their dominant hand (e.g. due to hemiparesis). However, each session was conducted using the same hand. Detailed descriptions of the tasks, instructions and preprocessing procedures have been published previously.^45,46^

**Beat perception** was assessed using the Beat Alignment Test (medium tempo). Twenty-four musical fragments from Bach’s ‘Badinerie’ and from Rossini’s ‘William Tell Overture’ [inter-beat interval (IBI) = 600 ms] were presented with a metronome superimposed onto the music. The task was to judge whether the metronome was aligned or not aligned with the musical beat. We calculated the sensitivity index (d’) based on the proportions of Hits for misaligned metronomes and of false alarms (misalignment was incorrectly classified as alignment).

**Synchronization consistency** was assessed using an externally paced tapping task with a metronome and music. The metronome consisted of a regular isochronous sequence of 60 piano tones (frequency = 1319 Hz) presented at two different tempos [inter-onset interval (IOI) = 600 ms, 450 ms]. Synchronization to music used musical excerpts from Bach’s ‘Badinerie’ and Rossini’s ‘William Tell Overture’ (64 quarter notes; IBI = 600 ms). Participants repeated the trials twice for each stimulus sequence. We calculated circular statistics, where each finger tap is represented by an angle (unitary vector) on a 360° polar scale (the circle represents the IOI / IBI of the stimuli). We used the logit transformed length of the resultant vector *R*, pooled across metronome and music conditions, as a measure for synchronization consistency, with higher values indicating more stable tap-to-beat timing (i.e. lower variability in relative phase).

**Rhythmic-motor variability** was assessed using a synchronization–continuation task. A metronome (10 isochronous tones) was presented in one of two tempos (IOI = 600 ms, 450 ms). The participants synchronized with the metronome and continued tapping at the same pace after the sequence stopped for a duration corresponding to 30 IOIs. Each tempo condition was performed twice. We calculated the coefficient of variation by dividing the standard deviation of the inter-tap intervals by the mean inter-tap interval.

#### Feasibility measures

**Self-reported difficulty and enjoyment** were assessed after each session using five-point Likert scales. Mean difficulty and enjoyment scores were calculated across all completed sessions.

**Training acceptability** was assessed post-intervention using four items rated on five-point Likert scales: (i) comfort with completing the training on the tablet, (ii) comfort with completing the training at home, (iii) overall satisfaction with the training programme, (iv) likelihood of recommending the Rhythm Workers app to a friend. A composite score was calculated as the mean of these four items.

**Training dose** was extracted from device log files as cumulative active playing time (within levels) and total session time (within the app).

#### Exploratory measures

##### Additional cognitive measures

Additional cognitive abilities were included in exploratory analyses. Alerting and orienting effects were derived from the ANT. The alerting effect, reflecting the ability to achieve and maintain an alert state, was calculated as [(Mean RT_no cue_ − Mean RT_double cue_)/Mean RT_double cue_]. The orienting effect, reflecting the selection of information from sensory input, was calculated as [(Mean RT_centre cue_ − Mean RT_spatial cue_)/Mean RT_spatial cue_]. Processing speed was measured by TMT-A completion time and memory span by summed forward digit and block span scores from the WMS-R. Subjective ratings of concentration, executive functions, well-being, energy level and quality of life were obtained using a self-constructed questionnaire with five-point Likert items. Mean scores were calculated for each domain.

##### Structural Imaging and Lesion Measures

Brain images were available for all 66 participants: *n* = 35 in-house 3 T Siemens MRI scans including T1-weighted imaging (1-mm isotropic) and fluid-attenuated inversion recovery (FLAIR); *n* = 19 clinically motivated MRIs (various scanners, partially different MR-sequences) and *n* = 12 CT scans. Circumscribed structural lesions were identified in 63 participants, while three participants showed no focal lesion. Lesions were manually delineated using <u>MRIcron</u>^47^ on T1-weighted images with FLAIR as reference or directly on CT images. The lesion masks were then normalized to stereotactic Montreal Neurological Institute (MNI) space using <u>SPM12</u> and the <u>Clinical</u> <u>Toolbox</u>.^48^ Normalization was performed using the unified segmentation approach^49^ with estimation of normalization parameters restricted to healthy tissue.^50^ As a measure of individual lesion load, we calculated the diameter of a sphere. This provides an approximation of lesion extent, assuming that lesions are approximately spheroidal rather than planar.

##### Lesion Network Mapping and Network Damage Scores

Lesion network mapping^51,52^ was used to derive quantitative lesion-based network measures for each participant. Lesion network analyses were performed in MATLAB (R2024a; MathWorks, Natick, MA, USA) using the <u>Lead-DBS toolbox</u>.^53^ The full workflow is illustrated in Fig. 1. The binary lesion masks were used as seeds in the GSP1000 normative resting-state functional connectome.^54^ For each lesion mask, voxel-wise functional connectivity with the rest of the brain was estimated. Correlation values were Fisher z-transformed and averaged across lesioned voxels, resulting in an individual lesion connectivity map representing lesion-associated functional connectivity. To derive Network Damage Scores (NDS), we adapted the overlap-based approach previously described.^55^ First, lesion connectivity maps were thresholded and binarized using a Fisher z threshold of Fz > 0.2. Next, the binarized lesion connectivity maps were overlaid with predefined functional network masks derived from the Schaefer–Yeo network atlas^56^ and the Melbourne Subcortex Atlas^57^. For each participant and network, NDS was calculated as the percentage of network voxels overlapping with the binarized lesion connectivity map [NDS = (lesion-network voxels overlapping with the network mask / total voxels in the network mask) × 100]. Higher NDS values indicate that a larger proportion of a given functional network was functionally connected to the lesion and therefore potentially affected by network disruption.

**Figure 1.**
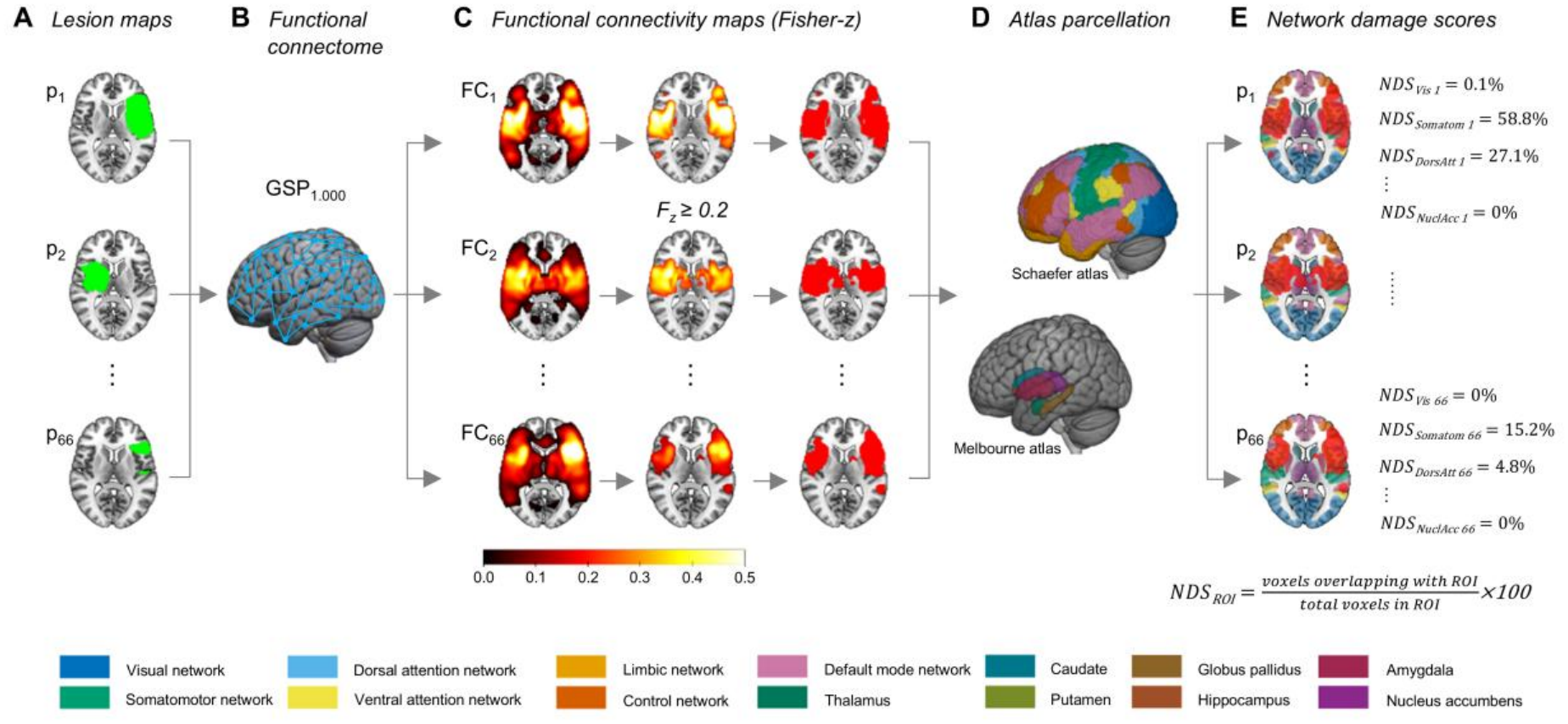
Lesion network mapping workflow and derivation of network damage scores. (**A**) Individual lesion masks were used as seed regions for lesion network mapping. (**B**) Functional connectivity was derived using a normative resting-state functional connectome. (**C**) Individual Fisher-z-transformed lesion connectivity maps were generated and thresholded at Fz > 0.2. (**D**) Predefined cortical network and subcortical atlas masks were used to quantify network involvement. (**E**) Network damage scores (NDS) were calculated as the percentage overlap between each lesion connectivity map and the respective network or subcortical mask.

### Statistical analysis

All statistical analyses were conducted in R (version 4.5.2; R Foundation for Statistical Computing, Vienna, Austria). All tests of model coefficients in the randomized and pooled longitudinal analyses were two-sided, with a significance level of α = 0.05.

#### Power analysis

An *a priori* power analysis was conducted using G*Power^58^ for a repeated-measures ANOVA testing the group-by-time interaction, with two groups and two measurement points. Based on previous studies, a large effect size was assumed for improvements in rhythmic skills (η² = .23)^31^ and a moderate effect size was assumed for improvements in executive functions (η_p_² = .112).^8^ Using the latter estimate (*f* = 0.355), α = .05, a power of 80%, the *a priori* power analysis^59^ indicated that a total sample size of *N* = 66 would provide sufficient power to detect group-by-time interactions.

#### Randomized controlled effect

The randomized controlled effect was analyzed using linear mixed-effects models with group, time and their interaction as fixed effects and a random intercept for participant. Models included data from baseline (T1) and post-test (T2). The group-by-time interaction compared T1–T2 change between groups. Both intention-to-treat (ITT) and per-protocol (PP) analyses were conducted. ITT analyses included all randomized participants and were estimated using maximum likelihood. PP analyses (estimated using restricted maximum likelihood) only included participants who completed all measurements and adhered to the training protocol. Confirmatory analyses comprised cognitive and rhythmic measures. Cognitive outcomes included the ANT conflict effect, the TAP incompatibility effect, the TMT flexibility index and WMS-R backward span. Rhythmic outcomes included Beat Alignment Test d′, paced tapping indexed by vector length logit and continuation tapping indexed by the coefficient of variation of inter-tap intervals. Additional exploratory control outcomes included the ANT alerting and orienting effect, TMT-A processing speed, WMS-R forward span and subjective outcomes. For the randomized controlled effect, standardized effect sizes (*d*_ppc2_) were calculated as the difference in pre–post change between groups divided by the pooled baseline standard deviation. *P*-values for confirmatory outcomes were Holm-corrected separately for cognitive and rhythmic outcomes. Exploratory control and subjective outcome analyses are reported with uncorrected *P*-values.

#### Pooled longitudinal effect

To examine whether performance improved following the intervention and whether these improvements remained evident at 3-month follow-up, we conducted pooled longitudinal analyses. Because participants in the WCG received the same intervention after the waiting period and did not show significant changes over the waiting period, both groups were combined according to intervention phase. Pre-intervention corresponded to IG T1 and WCG T2, post-intervention corresponded to IG T2 and WCG T3 and 3-month follow-up corresponded to IG T3 and WCG T4. Linear mixed-effects models were fitted with intervention phase as a fixed effect and a random intercept for participant. Phase was represented by two dummy-coded contrasts, with pre-intervention as the reference category. The first contrast tested change from pre-intervention to post-intervention and the second contrast tested change from pre-intervention to 3-month follow-up. This estimated immediate and longer-term changes without assuming linearity. Models were estimated using maximum likelihood and included all available observations. Within-person effect sizes (*d*_within_) were calculated for each contrast as the mean change divided by the standard deviation of the individual change scores. *P*-values for confirmatory outcomes were Holm-corrected separately for cognitive and rhythmic outcomes and separately for each contrast.

#### Exploratory moderator analyses

Exploratory moderator analyses were conducted using the pooled longitudinal dataset. For each confirmatory outcome, linear mixed-effects models were fitted with the two phase contrasts, the respective moderator and the interactions between each phase contrast and the moderator as fixed effects, as well as a random intercept for participant. Interactions with the post-intervention and follow-up contrasts tested whether the moderator was associated with pre–post and pre–follow-up changes, respectively. All continuous moderators were z-standardized before analysis. To assess whether the inclusion of the interaction terms improved model fit, each moderator model was compared with a reduced model that included the same main effects but omitted the moderator-by-phase interactions. Model fit was evaluated using the Akaike information criterion (AIC) and Bayesian information criterion (BIC), with lower values indicating a better balance between model fit and complexity.

Moderators included age, general musical sophistication, video gaming history, cumulative training time, training acceptability, log-transformed time since injury, lesion size and log-transformed NDS. Only NDS showing sufficient inter-individual variability were included in the moderator analyses. Their distributions are shown in Supplementary Fig. 2. Included scores comprised the control, default mode, dorsal attention, ventral attention and somatomotor networks, as well as the caudate, globus pallidus, putamen and thalamus.

#### Model diagnostics and missing data

Linear mixed-effects models allowed participants with incomplete data to be retained under the missing-at-random assumption. For one participant, the TAP incompatibility task could not be administered because of hemianopia. Models were fitted using the *lme4*^60^ and *lmerTest*^61^ packages. Model assumptions were assessed by visual inspection of residual-versus-fitted plots and Q-Q plots. Potentially influential cases were examined at the participant level using Cook’s distance, as implemented in the *influence.ME*^62^ package. To assess whether the findings were driven by influential participants, sensitivity analyses were conducted by re-estimating models after excluding participants with Cook’s distance values exceeding 4/*N*. These analyses were restricted to the ITT models of the randomized controlled effects and the pooled longitudinal models for the primary outcomes.

## Results

### Participant flow and baseline characteristics

Participant flow through the trial is presented in Fig. 2, following the Consolidated Standards of Reporting Trials (CONSORT) 2025.^63^ A total of 425 patients with neurological disorders were assessed for eligibility, of whom 359 were excluded. Sixty-six eligible participants provided written informed consent and were randomized to the immediate IG (*n* = 34) or WCG (*n* = 32). ITT analyses of the randomized controlled effect were based on all 66 participants. One participant dropped out during the 4-week intervention period and one during the waiting period; therefore, the PP analysis of the randomized controlled effect was based on 64 participants. All remaining participants in the WCG subsequently received the intervention and completed the post-training assessment at T3. However, one participant did not engage with the training app. At the 3-month follow-up assessment, one participant in the IG discontinued because of time constraints. For the pooled longitudinal analyses, pre-training, post-training and follow-up assessments were defined as T1, T2 and T3 for the IG and as T2, T3 and T4 for the WCG. These analyses included all participants with an available pre-training assessment. Because one participant in the WCG dropped out after T1 and therefore had no pre-training assessment, the pooled longitudinal analysis was based on 65 participants.

**Figure 2.**
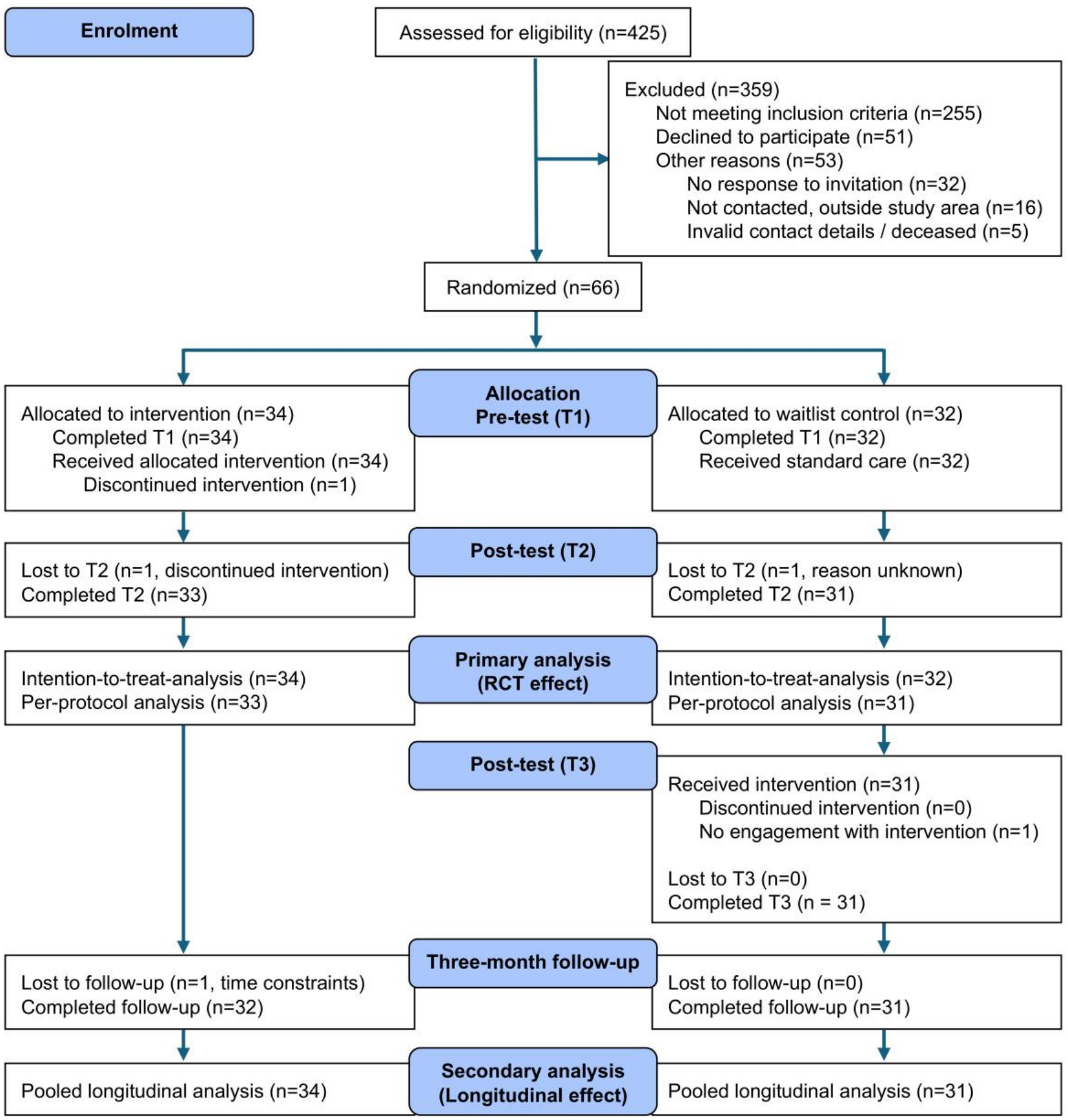
Participant flow and study design. Flow diagram showing participant enrolment, allocation, assessment time points, follow-up and inclusion in the intention-to-treat, per-protocol and pooled longitudinal analyses.

Baseline demographic, clinical and behavioural characteristics are presented in Table 1. The groups were broadly similar at baseline, with most standardized mean differences (SMD) below 0.25; larger chance imbalances were observed for ANT conflict performance (SMD = 0.48), with better performance in the WCG and WMS-R forward span (SMD = 0.55), with better performance in the IG. Concomitant treatment exposure at baseline was similar between groups (SMD = −0.12). No formal statistical tests of baseline differences were conducted, in accordance with CONSORT recommendations.

**Table 1.** Baseline characteristics.

| Characteristic | Total<br>(*n* = 66) | Intervention Group<br>(*n* = 34) | Waitlist Control Group<br>(*n* = 32) | SMD |
|---|---|---|---|---|
| Demographics |  |  |  |  |
| Age, years | 56.14 (10.56) | 55.18 (9.71) | 57.16 (11.46) | -0.19 |
| Gender (female/male/diverse) | 25/41/0 | 12/22/0 | 13/19/0 | - |
| Educational attainment (low/middle/high)<sup>a</sup> | 2/44/20 | 2/22/10 | 0/22/10 | - |
| Handedness (right/left/both)<sup>b</sup> | 63/1/2 | 33/0/1 | 30/1/1 | - |
| Clinical information |  |  |  |  |
| Aetiology (stroke/TBI/tumour/other) | 54/5/6/1 | 27/3/3/1 | 27/2/3/0 | - |
| Time since injury, months | 46.44 (62.45) | 44.91 (49.79) | 48.06 (74.39) | -0.05 |
| Lesion load as diameter of a sphere | 36.47 (18.77) | 35.88 (19.41) | 37.11 (18.34) | -0.07 |
| Current treatments, hours/week | 1.67 (1.74) | 1.57 (1.53) | 1.77 (1.97) | -0.12 |
| Musical and gaming background |  |  |  |  |
| Gold-MSI F1, Active engagement | 28.86 (8.37) | 28.26 (7.83) | 29.5 (9) | -0.15 |
| Gold-MSI F2, Perceptual abilities | 39.2 (8.51) | 38.35 (7.64) | 40.09 (9.38) | -0.20 |
| Gold-MSI F3, Musical training | 13.98 (6.52) | 13.76 (6.41) | 14.22 (6.73) | -0.07 |
| Gold-MSI F4, Emotions | 27.71 (5.87) | 27.32 (6.08) | 28.12 (5.7) | -0.14 |
| Gold-MSI F5, Singing abilities | 19.55 (7.92) | 18.91 (7.61) | 20.22 (8.31) | -0.16 |
| Gold-MSI FG, General sophistication | 52.17 (14.79) | 50.44 (13.22) | 54 (16.31) | -0.24 |
| Video gaming history | 2.74 (1.17) | 2.85 (1.21) | 2.62 (1.13) | 0.19 |
| Cognitive measures |  |  |  |  |
| ANT Conflict effect | 0.21 (0.11) | 0.24 (0.13) | 0.19 (0.07) | 0.48 |
| ANT Alerting effect | 0.05 (0.05) | 0.04 (0.05) | 0.05 (0.05) | -0.10 |
| ANT Orienting effect | 0.06 (0.06) | 0.06 (0.07) | 0.06 (0.06) | 0.02 |
| TAP Incompatibility effect<sup>c</sup> | 0.18 (0.13) | 0.18 (0.1) | 0.18 (0.15) | 0.01 |
| TMT-A Speed | 44.2 (25.93) | 42.59 (29.63) | 45.91 (21.66) | -0.13 |
| TMT Flexibility index<sup>d</sup> | 1.38 (1.13) | 1.4 (1.35) | 1.35 (0.86) | 0.05 |
| WMS-R Forward span | 13.97 (2.83) | 14.71 (2.47) | 13.19 (3.02) | 0.55 |
| WMS-R Backward span | 12.24 (3.16) | 12.53 (2.69) | 11.94 (3.61) | 0.19 |
| Rhythmic measures |  |  |  |  |
| BAT, *d*′ | 2.05 (0.98) | 2.03 (1.07) | 2.06 (0.89) | -0.03 |
| Paced tapping, vector length logit | 2.49 (1.17) | 2.52 (1.2) | 2.45 (1.17) | 0.05 |
| Continuation tapping, CV of ITI | 0.06 (0.02) | 0.06 (0.02) | 0.05 (0.01) | 0.24 |

Data are presented as mean (SD) for continuous variables and *n* for categorical variables. ANT = Attention Network Test; BAT = Beat Alignment Test; CV = coefficient of variation; Gold-MSI = Goldsmiths Musical Sophistication Index; ITI = inter-tap interval; SMD = standardized mean difference; TAP = Test of Attentional Performance; TBI = traumatic brain injury; TMT = Trail Making Test; WMS-R = Wechsler Memory Scale–Revised.
<sup>a</sup> Educational attainment was categorized as low (≤9 years), middle (10–11 years), or high (≥12 years).
<sup>b</sup> Assessed using the Edinburgh Handedness Inventory.
<sup>c</sup> TAP scores were relativized as (incompatible − compatible)/compatible.
<sup>d</sup> TMT flexibility index was calculated as (B − A)/A.

### Feasibility, adherence and acceptability

Table 2 summarizes training data. Mean total session time was 532 min ( *SD* = 243), within the prespecified 400–600-min target. Overall, 48 of 64 participants (75%) reached the minimum target of 400 min. Self-reported difficulty was moderate, whereas enjoyment and ratings of training acceptability were high. No adverse events were spontaneously reported during the intervention period or in the post-intervention questionnaire.

**Table 2.** Training-related descriptives.

| Measure | Total | Intervention Group | Waitlist Control Group | SMD |
|---|---|---|---|---|
| Self-reported training experience |  |  |  |  |
| Difficulty | 2.91 (0.65) | 2.92 (0.53) | 2.9 (0.75) | 0.02 |
| Enjoyment | 3.79 (0.8) | 3.83 (0.79) | 3.75 (0.82) | 0.10 |
| Training acceptability |  |  |  |  |
| Comfort with tablet-based training | 4.2 (0.88) | 4.15 (0.94) | 4.26 (0.82) | -0.12 |
| Comfort with home-based training | 4.64 (0.68) | 4.55 (0.83) | 4.74 (0.44) | -0.29 |
| Overall satisfaction with training | 4.14 (0.91) | 4.06 (1.09) | 4.23 (0.67) | -0.18 |
| Likelihood of recommending the app | 4.08 (1) | 3.94 (1.14) | 4.23 (0.8) | -0.29 |
| Training acceptability composite score | 4.27 (0.7) | 4.17 (0.82) | 4.36 (0.52) | -0.27 |
| Training dose |  |  |  |  |
| Cumulative active training time, min | 412.01 (189.41) | 372.43 (188.32) | 454.15 (184.26) | -0.44 |
| Cumulative total session time, min | 532.46 (242.68) | 478.09 (239.02) | 590.33 (236.69) | -0.47 |

Data are presented as mean (SD). Self-reported difficulty, enjoyment, and training acceptability items were rated on 5-point Likert scales. Higher scores indicate greater difficulty, enjoyment, comfort, satisfaction, and likelihood of recommending the app. The training acceptability composite score was calculated as the average of the four training acceptability items. Cumulative active training time refers to active gameplay time in game levels. Cumulative total session time refers to total time spent in de app. SMD = standardized mean difference.

### Efficacy of the intervention

#### Randomized controlled effects

Randomized intervention effects in the ITT sample are presented in Table 3. A significant group-by-time interaction was observed for paced tapping synchronization consistency (pooled for tapping to metronome and music), indicating a greater pre–post improvement in the IG than in the WCG [*b* = 0.45, SE = 0.16, 95% CI (0.12, 0.78), Holm-adjusted *P* = .023, *d*_ppc2_ = 0.37; Fig. 3A]. The ANT conflict effect and continuation tapping variability showed group-by-time interactions, but these did not remain significant after Holm adjustment for multiple comparisons (Fig. 3B–C). No significant intervention effects were observed for beat perception, TAP incompatibility, TMT flexibility and WMS-R backward span (Supplementary Fig. 3A–D). PP analyses yielded the same pattern of findings (Supplementary Table 1). Sensitivity analyses excluding influential participants confirmed the intervention effect on paced tapping synchronization consistency (Holm-adjusted *P* = .004) and additionally showed a significant intervention effect on continuation tapping variability (Holm-adjusted *P* = .002; Supplementary Table 2). No significant group-by-time interactions were observed for patient-reported outcomes or exploratory control measures (Supplementary Tables 3 and 4; Supplementary Figs 4A–D and 5A–D).

**Figure 3.**
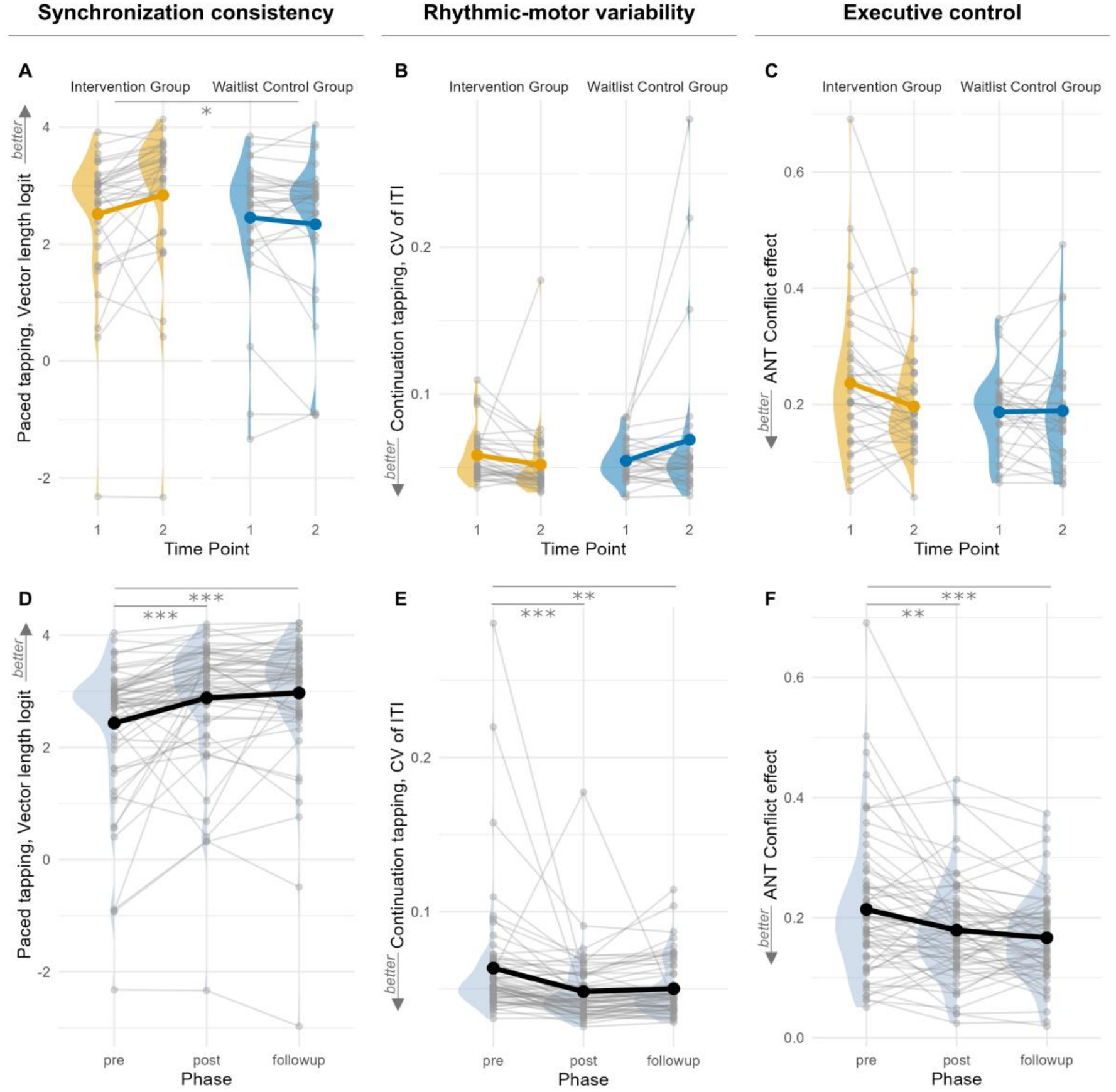
Individual and group-level trajectories of primary outcomes. Individual trajectories and group-level changes in primary outcomes are shown. (**A–C**) Panels depict changes separately for the intervention group (IG) and waitlist control group (WCG) as examined in the randomized controlled analyses. (**D–F**) Panels show the pooled longitudinal trajectories across both groups following the intervention. Thin grey points and lines represent individual participant observations and trajectories, while thick points and lines indicate observed group means and mean trajectories for the IG (orange), WCG (blue) and pooled sample (black). Half-violin plots illustrate the distribution of the observed data at each assessment occasion. For synchronization consistency, higher values reflect better performance, whereas lower values reflect better performance for rhythmic-motor variability and executive control. Significance levels (stars) are based on Holm-corrected *P*-values: * *P* < .05, ** *P* < .01, *** *P* < .001.

**Table 3.** Randomized intervention effects in the intention-to-treat sample.

| Outcome | Group | T1, mean (SD) | T2, mean (SD) | *b* (SE) | 95% CI | *P*<sub>uncorr</sub> | *P*<sub>Holm</sub> | *d*<sub>ppc2</sub> |
|---|---|---|---|---|---|---|---|---|
| ANT Conflict effect | IG | 0.24 (0.13) | 0.20 (0.08) | -0.04 (0.02) | [-0.08, -0.00] | .031 | .125 | -0.41 |
|  | WCG | 0.19 (0.07) | 0.19 (0.10) |  |  |  |  |  |
| TAP Incompatibility effect | IG | 0.18 (0.10) | 0.14 (0.09) | -0.02 (0.03) | [-0.08, 0.03] | .374 | 1.000 | -0.17 |
|  | WCG | 0.18 (0.15) | 0.16 (0.13) |  |  |  |  |  |
| TMT Flexibility index | IG | 1.40 (1.35) | 1.20 (1.01) | -0.16 (0.21) | [-0.58, 0.27] | .457 | 1.000 | -0.11 |
|  | WCG | 1.35 (0.86) | 1.28 (0.98) |  |  |  |  |  |
| WMS-R Backward span | IG | 12.53 (2.69) | 12.82 (2.49) | -0.11 (0.53) | [-1.17, 0.96] | .841 | 1.000 | -0.10 |
|  | WCG | 11.94 (3.61) | 12.55 (3.11) |  |  |  |  |  |
| BAT, *d*′ | IG | 2.03 (1.07) | 2.10 (1.06) | 0.02 (0.17) | [-0.33, 0.36] | .929 | .929 | 0.02 |
|  | WCG | 2.06 (0.89) | 2.12 (0.97) |  |  |  |  |  |
| Paced tapping, vector length logit | IG | 2.52 (1.20) | 2.84 (1.27) | 0.45 (0.16) | [0.12, 0.78] | .008 | .023* | 0.37 |
|  | WCG | 2.45 (1.17) | 2.34 (1.30) |  |  |  |  |  |
| Continuation tapping, CV of ITI | IG | 0.06 (0.02) | 0.05 (0.03) | -0.02 (0.01) | [-0.04, -0.00] | .028 | .056 | -1.30 |
|  | WCG | 0.05 (0.01) | 0.07 (0.05) |  |  |  |  |  |

T1 and T2 values are presented as observed mean (SD). The regression coefficients, standard errors, 95% confidence intervals and *P* values refer to the group × time interaction in the linear mixed-effects models. Holm-adjusted *P* values were calculated separately for the cognitive and rhythmic outcome families. The effect size *d*<sub>ppc2</sub> represents the between-group difference in pre–post change standardized by the pooled baseline standard deviation. T1 = baseline; T2 = post-intervention for the intervention group and post-waiting period for the waitlist control group; ANT = Attention Network Test; BAT = Beat Alignment Test; CI = confidence interval; CV = coefficient of variation; IG = intervention group; ITI = inter-tap interval; SE = standard error; TAP = Test of Attentional Performance; TMT = Trail Making Test; WCG = waitlist control group; WMS-R = Wechsler Memory Scale–Revised. \**P* < .05.

**Table 4.** Pooled longitudinal changes following the intervention.

|  | Pre pooled | Post pooled | 3-month FU | Pre vs. Post |  |  |  |  | Pre vs. FU |  |  |  |  |
| Outcome | mean (SD) | mean (SD) | mean (SD) | *b* (SE) | 95% CI | *P*<sub>uncor</sub> | *P<sub>Holm</sub>* | *d*<sub>within</sub> | *b* (SE) | 95% CI | *P*<sub>uncor</sub> | *P<sub>Holm</sub>* | *d*<sub>within</sub> |
|---|---|---|---|---|---|---|---|---|---|---|---|---|---|
| ANT Conflict effect | 0.21 (0.12) | 0.18 (0.08) | 0.17 (0.07) | -0.03 (0.01) | [-0.05, -0.02] | < .001 | .002** | -0.42 | -0.05 (0.01) | [-0.07, -0.03] | < .001 | < .001*** | -0.50 |
| TAP Incompatibility effect | 0.17 (0.11) | 0.16 (0.12) | 0.14 (0.09) | -0.01 (0.01) | [-0.04, 0.02] | .503 | 1.000 | -0.09 | -0.03 (0.01) | [-0.06, -0.00] | .044 | .133 | -0.29 |
| TMT Flexibility index | 1.34 (1.18) | 1.35 (1.31) | 1.38 (0.99) | -0.00 (0.13) | [-0.26, 0.26] | .999 | 1.000 | -0.00 | 0.03 (0.13) | [-0.23, 0.29] | .799 | .799 | 0.04 |
| WMS-R Backward span | 12.54 (2.87) | 12.58 (2.71) | 13.03 (3.12) | 0.12 (0.29) | [-0.46, 0.70] | .686 | 1.000 | 0.07 | 0.55 (0.29) | [-0.04, 1.13] | .066 | .133 | 0.25 |
| BAT, *d*′ | 2.07 (1.01) | 2.19 (1.09) | 2.30 (0.94) | 0.13 (0.09) | [-0.04, 0.30] | .128 | .128 | 0.18 | 0.23 (0.09) | [0.06, 0.40] | .009 | .009** | 0.35 |
| Paced tapping, vector length logit | 2.43 (1.24) | 2.88 (1.11) | 2.97 (1.13) | 0.46 (0.10) | [0.26, 0.66] | < .001 | < .001*** | 0.50 | 0.54 (0.10) | [0.34, 0.74] | < .001 | < .001*** | 0.65 |
| Continuation tapping, CV of ITI | 0.06 (0.04) | 0.05 (0.02) | 0.05 (0.02) | -0.02 (0.00) | [-0.02, -0.01] | < .001 | < .001*** | -0.38 | -0.01 (0.00) | [-0.02, -0.01] | .002 | .003** | -0.36 |

Pre-training, post-training and 3-month follow-up values are presented as observed mean (SD). Pooled pre-training values comprise IG T1 and WCG T2, pooled post-training values comprise IG T2 and WCG T3, and follow-up values comprise IG T3 and WCG T4. The regression coefficients, standard errors, 95% confidence intervals and *P* values refer to the pre-training versus post-training and pre-training versus follow-up contrasts in the linear mixed-effects models. Holm-adjusted P values were calculated separately for the cognitive and rhythmic outcome families and separately for each contrast. The effect size *d*<sub>within</sub> represents the standardized within-participant change for each contrast. ANT = Attention Network Test; BAT = Beat Alignment Test; CI = confidence interval; CV = coefficient of variation; FU = follow-up; IG = intervention group; ITI = inter-tap interval; SE = standard error; TAP = Test of Attentional Performance; TMT = Trail Making Test; WCG = waitlist control group; WMS-R = Wechsler Memory Scale–Revised. \*\**P* < .01. \*\*\**P* < .001.

#### Longitudinal effects

Pooled longitudinal results appear in Table 4. Significant improvements from pre-training to post-training and from pre-training to 3-month follow-up were observed for paced tapping synchronization consistency, continuation tapping variability and ANT conflict performance (all Holm-adjusted *P* ≤ .003; Fig. 3D–F). Beat perception improved from pre-training to 3-month follow-up only (Holm-adjusted *P* = .009; Supplementary Fig. 3H). No significant longitudinal changes were observed for TAP incompatibility, TMT flexibility or WMS-R backward span (Supplementary Fig. 3E–G). Sensitivity analyses after exclusion of influential participants yielded the same pattern of findings (Supplementary Table 5). No significant changes were observed for patient-reported outcomes (Supplementary Table 6; Supplementary Fig. 4E–F). Exploratory analyses of control measures showed longitudinal changes in ANT alerting and TMT-A processing speed at the unadjusted level (Supplementary Table 7; Supplementary Fig. 5E–F).

### Moderators of intervention-related improvement

Exploratory moderator analyses of pooled longitudinal changes are presented in Supplementary Table 8. Higher cumulative training time was associated with greater pre–post improvement in paced tapping synchronization consistency [*b* = 0.35, SE = 0.10, 95% CI (0.15, 0.55), Holm-adjusted *P* = .011; Fig. 4A]. The moderator model showed improved fit according to AIC (ΔAIC = −7.97), whereas BIC did not favor the more complex model (ΔBIC = 1.75). Greater dorsal attention network damage was associated with greater improvement in ANT conflict performance both from pre-training to post-training [*b* = −0.04, SE = 0.01, 95% CI (−0.06, −0.02), Holm-adjusted *P* = .002; Fig. 4B] and from pre-training to 3-month follow-up [*b* = −0.03, SE = 0.01, 95% CI (−0.05, −0.01), Holm-adjusted *P* = .041; Fig. 4C]. The moderator model showed better fit than the corresponding base model (ΔAIC = −11.07; ΔBIC = −1.44). No other moderator-by-contrast interactions remained significant after Holm adjustment.

**Figure 4.**
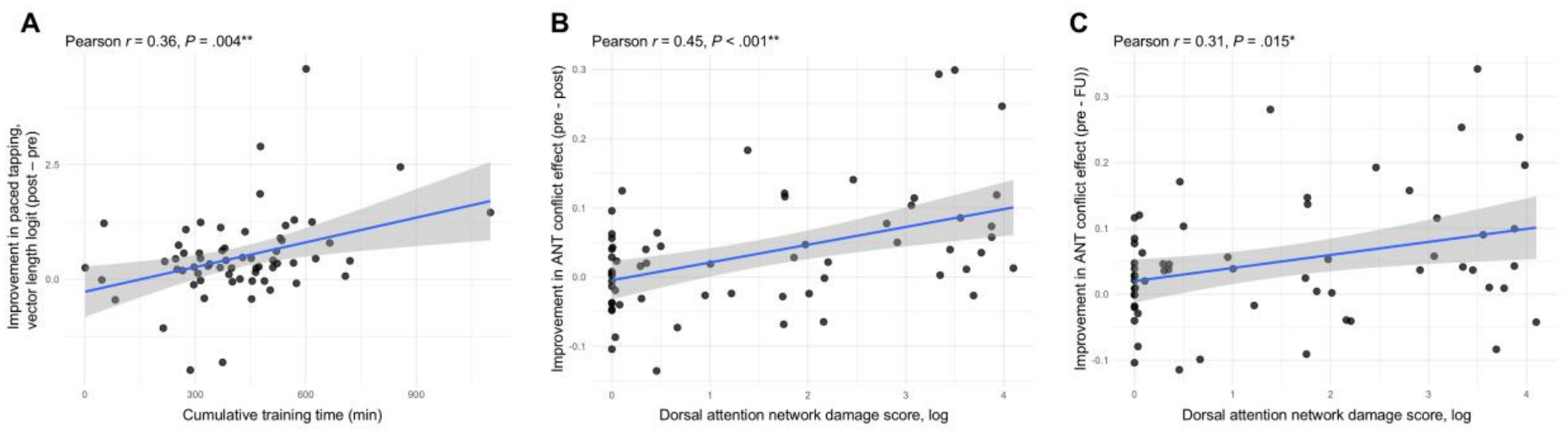
Associations of training dose and dorsal attention network damage with training-related improvement. (**A**) Greater cumulative training time was associated with greater improvement in synchronization consistency from pre- to post-training. (**B**) Greater dorsal attention network damage was associated with greater immediate improvement in executive control from pre- to post-training. (**C**) Greater dorsal attention network damage was associated with greater sustained improvement in executive control from pre-training to 3-month follow-up. Points represent individual participants and lines represent fitted linear associations. Shaded areas indicate 95% confidence intervals.

## Discussion

In this randomized waitlist-controlled trial, we evaluated a 4-week, self-administered rhythm-based home intervention in individuals with acquired brain injury and cognitive impairment. The intervention showed good adherence and acceptability. In the randomized comparison, synchronization consistency improved relative to the waiting period, whereas no other effect remained significant after correction for multiple comparisons. Pooled longitudinal analyses also showed improvements in synchronization consistency, along with improvements in rhythmic-motor variability (i.e. reduced variability) and executive control, all of which were still evident at 3-month follow-up. Exploratory analyses indicated that greater cumulative training time was associated with larger improvements in synchronization consistency, while greater dorsal attention network damage was associated with greater improvements in executive control.

### The home-based intervention was feasible and well accepted

The 4-week intervention showed good feasibility in individuals with chronic acquired brain injury and cognitive impairment. Only three of 66 participants discontinued across the study, including one during active intervention. Mean total session time fell within the prespecified target of 400–600 min, with 75% of participants reaching the minimum target. Adherence was high compared with previous studies of technology-facilitated home-based rehabilitation after stroke,^64^ and participants reported high enjoyment and acceptability. Flexible scheduling, shorter sessions and the option to exceed the prescribed dose may have supported engagement. Moderate perceived difficulty suggests that performance-dependent progression maintained an appropriate challenge. Although adverse events were not systematically assessed, none were spontaneously reported during the intervention or in the post-intervention questionnaire. These results extend Rhythm Workers feasibility findings in other populations^29-34^ to acquired brain injury. Given the initial instruction and weekly calls, feasibility may not generalize to unsupported home use.

### Effects on rhythmic abilities

The clearest intervention effect was observed for synchronization consistency, which was the trained domain. The IG showed greater improvements in the temporal stability of their finger taps relative to an external pacing sequence, while the WCG showed no change. Pooled longitudinal improvements persisted at 3-month follow-up and were robust in sensitivity analyses, with moderate effect sizes. These results confirm that sensorimotor synchronization can be trained even in the chronic stage of acquired brain injury following a relatively brief intervention of approximately 7–10 h. The finding aligns with previous applications of Rhythm Workers in Parkinson’s disease,^31^ ADHD^32^, autism^34^ and developmental stuttering.^33^ The clear effect on synchronization consistency is plausible given that synchronizing movements to an external musical beat constituted the core component of the intervention. Furthermore, greater cumulative training time was associated with larger improvements in synchronization consistency, suggesting a dose–response relationship. However, this exploratory association may also reflect individual differences in motivation or functional capacity.

For continuation tapping variability, the randomized intervention effect did not remain significant after correction for multiple comparisons but was significant after exclusion of four influential participants. These participants showed unusually large changes between T1 and T2, potentially reflecting fluctuations in attention during testing. In the full sample, pooled longitudinal analyses also revealed improvements from pre-intervention to post-intervention that remained evident at 3-month follow-up. Taken together, the significant effect in the sensitivity analysis, the longitudinal improvements and the absence of comparable changes during the waiting period support an intervention-related improvement in rhythmic-motor variability. Differences in exposure to the intervention’s ‘Hard Mode’ may also have contributed to variability in response, as 18% of participants did not reach this stage. During ‘Hard Mode’, participants had to maintain the beat during brief silent intervals, resembling the synchronization–continuation paradigm and potentially engaging internal timing processes.

In contrast to rhythm production abilities, beat perception neither changed in the randomized comparison nor the pooled pre–post analysis. The absence of an intervention effect may be explained by differences in task demands: whereas the intervention focused on synchronizing finger movements with a musical beat, the Beat Alignment Test taps more into explicit beat perception and decision-making. This distinction is also supported by our previous finding that executive functions were associated with rhythm production but not beat perception.^27^ A similar pattern of improvements in rhythm production without significant changes in beat perception has been reported in previous Rhythm Workers studies involving children with ADHD^32^ and autism.^34^ The improvement observed from pre-intervention to 3-month follow-up in the Beat Alignment Test is less readily attributable to the intervention and may reflect repeated testing.

### Effects on executive functioning

Evidence for transfer to executive functioning was limited, with improvements observed only in executive control assessed by the ANT. Although the randomized intervention effect on ANT conflict performance did not survive correction for multiple comparisons, pooled longitudinal analyses revealed improvements immediately after the intervention that remained evident at 3-month follow-up. These findings are consistent with previous Rhythm Workers studies in children with neurodevelopmental disorders, reporting improvements in interference control as assessed by Flanker tasks.^32-34^ Like the Flanker task, the ANT conflict measure requires resolving interference from irrelevant visual stimuli. This may suggest that rhythm-based training particularly benefits certain aspects of interference control. Alternatively, the ANT, with its relatively extensive trial-based assessment, may have been more sensitive to subtle changes in executive control than established neuropsychological tests. Indeed, no significant improvements emerged in neuropsychological measures of inhibitory control, cognitive flexibility or working memory.

Exploratory analyses further showed that participants with greater dorsal attention network damage showed larger improvements in ANT conflict performance. Given the role of this network in goal-directed, top-down attention,^65^ participants with greater network damage may have had more room for improvement enhancing compensatory executive mechanisms engaged during the intervention. These findings require replication, however they suggest that size and site of lesions contribute to individual differences in intervention response. Lesion network measures may therefore help identify patients who are more likely to benefit from rhythm-based training, potentially informing individualized treatment selection in neurorehabilitation.

### Limitations

The waitlist-controlled design did not account for non-specific effects of expectations, engagement or researcher contact. Future trials may explore active control conditions, conduct baseline assessments before revealing group allocation and use blinding where feasible.^18^ Although the prespecified sample size was achieved, the power analysis was based on a previous study investigating a 3-month music therapy intervention after traumatic brain injury.^8^ The assumed effect size may therefore have been too large for the shorter intervention examined here, potentially limiting the detection of smaller cognitive transfer effects. Adjustment for multiple confirmatory outcomes appropriately reduced the risk of false-positive findings but also reduced statistical power. The pooled longitudinal analyses had greater statistical power to detect within-participant changes than the randomized between-group comparison, which may explain the different findings. However, these analyses are also more susceptible to practice effects and other time-dependent changes. Moreover, the sample included individuals with different injury aetiologies, lesion locations and levels of impairment. While reflecting the heterogeneity encountered in neurorehabilitation, this variability may have obscured effects specific to particular patient subgroups. The exploratory moderator findings require independent replication given the number of analyses and the relatively small sample. Recent work questions lesion network mapping specificity because aggregated maps may reflect general properties of the normative connectome.^66^ Although we derived participant-level NDS from individual rather than aggregated lesion connectivity maps, connectome-related biases cannot be excluded.

## Conclusion

A 4-week, self-administered, rhythm-based home intervention was feasible, well accepted and improved synchronization consistency in individuals with chronic acquired brain injury. Evidence for cognitive transfer was limited: although executive control improved in pooled longitudinal analyses, the randomized between-group effect did not remain significant after correction for multiple comparisons. Moreover, no significant improvements were observed in other executive functions or patient-reported outcomes. Exploratory associations with training dose and dorsal attention network damage suggest potential sources of individual differences in intervention response. Overall, these findings support the feasibility and trainability of rhythm production after brain injury, while evidence for transfer to executive functioning remains preliminary.

## Data availability

De-identified data, derived lesion masks, analysis code and the study protocol (including the statistical analysis plan) are openly available in the Edmond research data repository (https://doi.org/10.17617/3.OSSDMN). Raw neuroimaging data are not included in the public repository because of participant privacy and data protection restrictions.

## Acknowledgements

We thank all neuropsychologists, neurologists and Anne-Kathrin Franz for their help in recruiting participants. We also thank Lio Kleine-Arndt and Tijana Tomčić for their assistance with data collection, Nicholas E. V. Foster, Kevin Jamey and Geoffrey Melia for their support with BAASTA and Rhythm Workers and all participants for taking part in the study. Artificial intelligence tools (ChatGPT, GPT-6 by OpenAI; Claude Sonnet 5.5 by Anthropic; and Sonar by Perplexity AI) were used to assist with debugging R and MATLAB scripts and improving grammar and phrasing during manuscript preparation. All code modifications and text revisions were critically reviewed and verified by the authors, who directed their use and take full responsibility for the scientific content, analyses and interpretations.

## Supplementary material

Supplementary material is available at *Brain* online.

