## Supplementary for "Digital rhythm-based home intervention after acquired brain injury: A randomized controlled trial"

**for**

**by**


Alina S. Löser, Hannah E. Zielke, Martje J. Rahlf, Simone Dalla Bella, Peter E. Keller, Arno Villringer, Hellmuth Obrig, Annerose Engel

#### Supplementary Fig. 1 Rhythm Workers training interface and gameplay

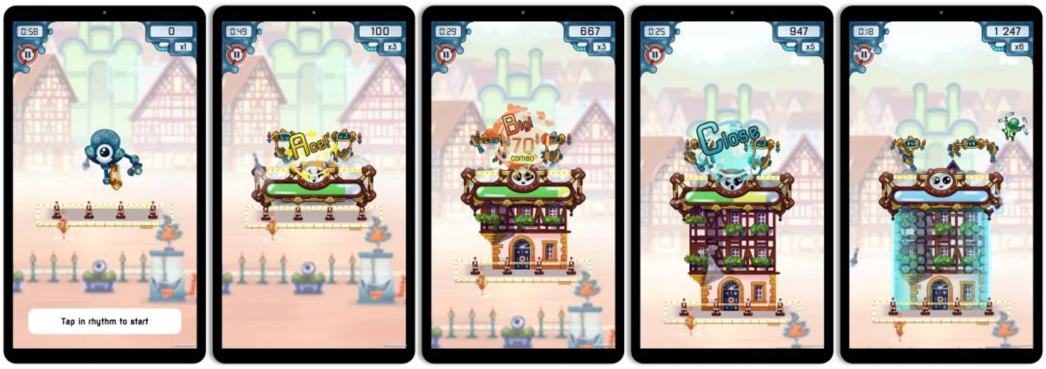


Screenshots illustrate a single training trial in the Rhythm Workers app. Participants tapped along with the musical rhythm and received performance-dependent visual feedback.

#### Supplementary Fig. 2 Distribution of network damage scores across cortical networks and subcortical structures

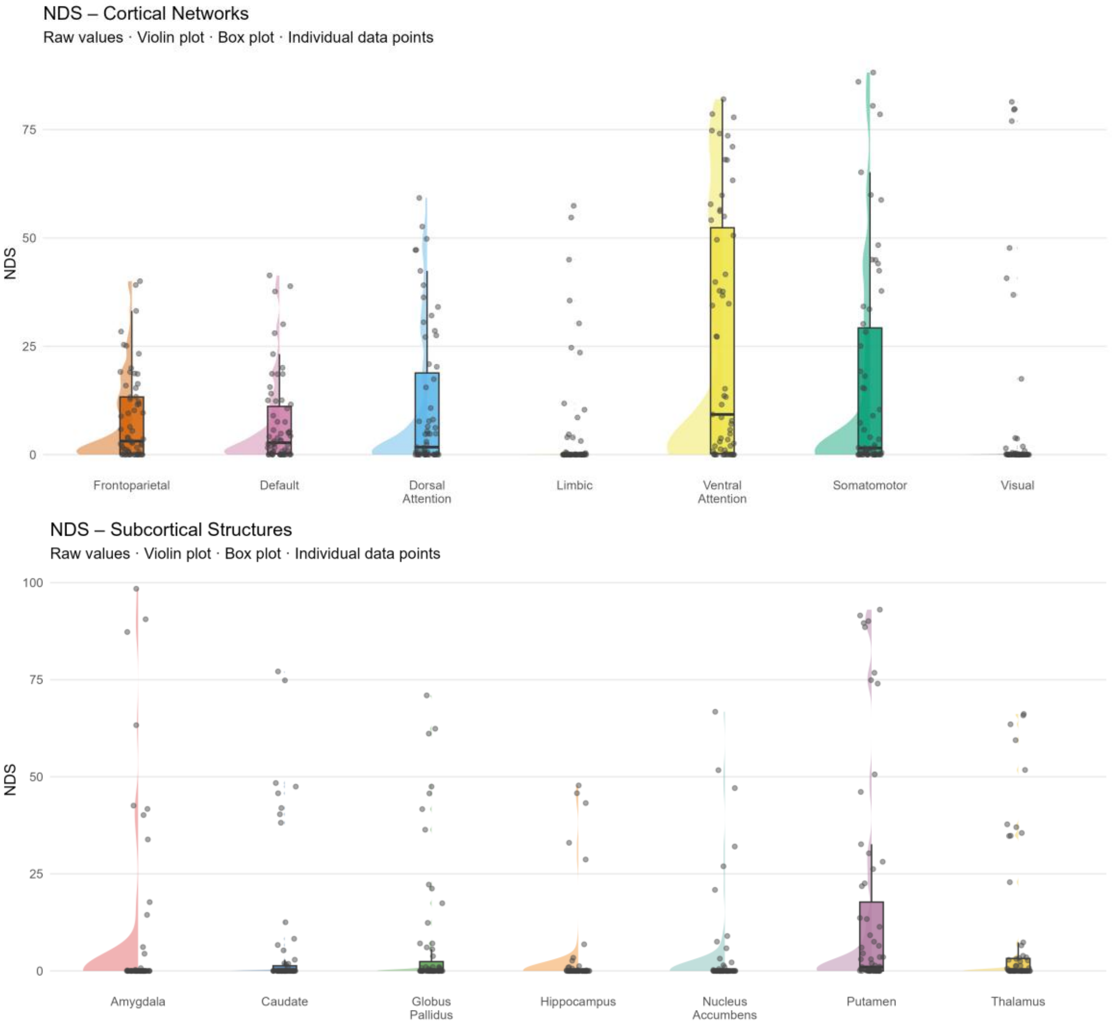


Half-violin plots show the distributions of raw network damage scores (NDS) across cortical functional networks and subcortical structures. Individual points represent participants. Higher NDS indicate greater lesion-related damage to the respective network or structure. Raw, untransformed NDS are displayed for descriptive purposes; NDS were log-transformed prior to the moderator analyses.

### Supplementary Fig. 3 Individual and group-level trajectories of primary outcomes

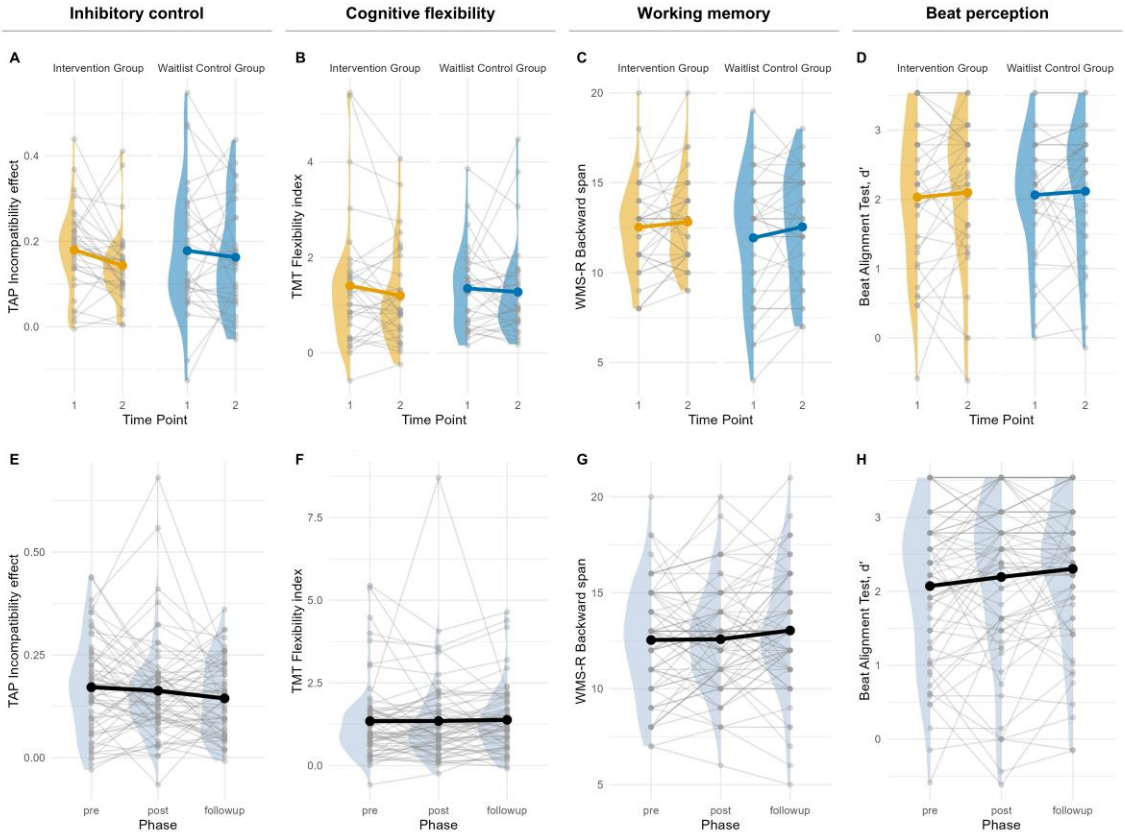



Individual trajectories and group-level changes in primary outcomes are shown. Panels **A–D** depict changes separately for the intervention group (IG) and waitlist control group (WCG) as examined in the randomized controlled analyses. Panels **E–H** show the pooled longitudinal trajectories across both groups following the intervention. Thin grey points and lines represent individual participant observations and trajectories, while thick points and lines indicate observed group means and mean trajectories for the IG (orange), WCG (blue), and pooled sample (black). Half-violin plots illustrate the distribution of the observed data at each assessment occasion.

### Supplementary Fig. 4 Individual and group-level trajectories of subjective outcomes

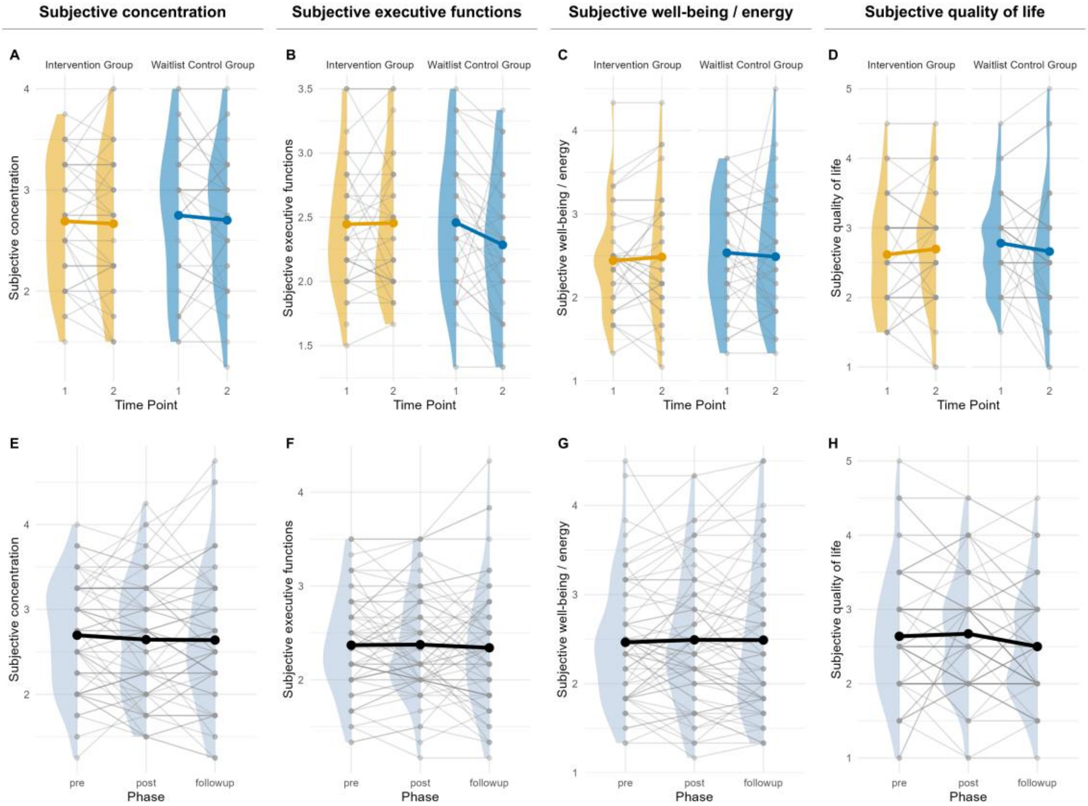


Individual trajectories and group-level changes in subjective outcomes are shown. Panels **A–D** depict changes separately for the intervention group (IG) and waitlist control group (WCG) as examined in the randomized controlled analyses. Panels **E–H** show the pooled longitudinal trajectories across both groups following the intervention. Thin grey points and lines represent individual participant observations and trajectories, while thick points and lines indicate observed group means and mean trajectories for the IG (orange), WCG (blue), and pooled sample (black). Half-violin plots illustrate the distribution of the observed data at each assessment occasion.

### Supplementary Fig. 5 Individual and group-level trajectories in exploratory control measures

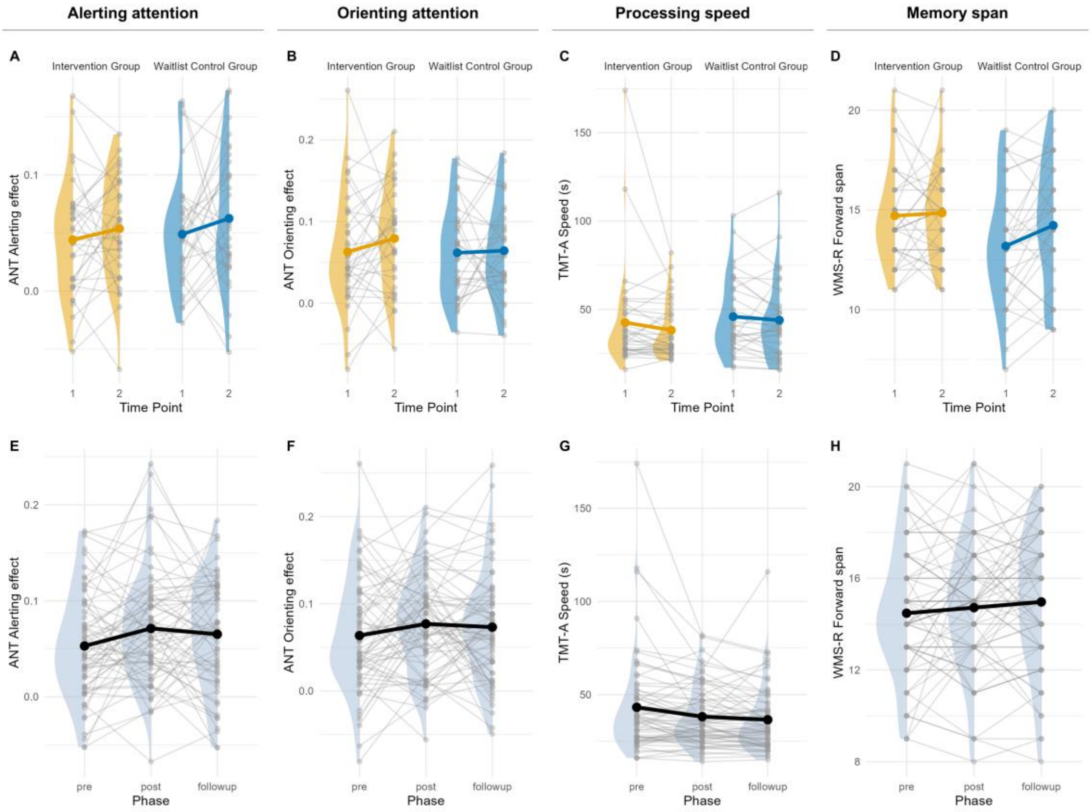


Individual trajectories and group-level changes in exploratory control measures are shown. Panels **A–D** depict changes separately for the intervention group (IG) and waitlist control group (WCG) as examined in the randomized controlled analyses. Panels **E–H** show the pooled longitudinal trajectories across both groups following the intervention. Thin grey points and lines represent individual participant observations and trajectories, while thick points and lines indicate observed group means and mean trajectories for the IG (orange), WCG (blue), and pooled sample (black). Half-violin plots illustrate the distribution of the observed data at each assessment occasion.

**Supplementary Table 1. Randomized intervention effects in the per-protocol sample**

| Outcome | Group | T1, mean (SD) | T2, mean (SD) | $b$ (SE) | 95% CI | $P_{uncorr}$ | $P_{Holm}$ | $d_{ppc2}$ |
|---|---|---|---|---|---|---|---|---|
| ANT Conflict effect | IG | 0.24 (0.13) | 0.20 (0.08) | -0.04 (0.02) | [-0.08, 0.00] | .033 | .131 | -0.42 |
| | WCG | 0.19 (0.07) | 0.19 (0.10) | | | | | |
| TAP Incompatibility effect | IG | 0.18 (0.10) | 0.14 (0.09) | -0.03 (0.03) | [-0.08, 0.03] | .335 | 1.000 | -0.21 |
| | WCG | 0.18 (0.15) | 0.16 (0.13) | | | | | |
| TMT Flexibility index | IG | 1.42 (1.37) | 1.20 (1.01) | -0.17 (0.22) | [-0.61, 0.26] | .428 | 1.000 | -0.15 |
| | WCG | 1.32 (0.86) | 1.28 (0.98) | | | | | |
| WMS-R Backward span | IG | 12.30 (2.38) | 12.82 (2.49) | -0.03 (0.54) | [-1.11, 1.05] | .951 | 1.000 | -0.01 |
| | WCG | 12.00 (3.65) | 12.55 (3.11) | | | | | |
| BAT, $d'$ | IG | 2.01 (1.07) | 2.10 (1.06) | 0.02 (0.18) | [-0.34, 0.37] | .930 | .930 | 0.02 |
| | WCG | 2.04 (0.89) | 2.12 (0.97) | | | | | |
| Paced tapping, Vector length logit | IG | 2.49 (1.20) | 2.84 (1.27) | 0.46 (0.17) | [0.12, 0.79] | .008 | .025* | 0.38 |
| | WCG | 2.44 (1.18) | 2.34 (1.30) | | | | | |
| Continuation tapping, CV of ITI | IG | 0.06 (0.02) | 0.05 (0.03) | -0.02 (0.01) | [-0.04, 0.00] | .031 | .062 | -1.30 |
| | WCG | 0.05 (0.01) | 0.07 (0.05) | | | | | |

T1 and T2 values are presented as observed mean (SD). The regression coefficients, standard errors, 95% confidence intervals and $P$ values refer to the group × time interaction in the linear mixed-effects models. Holm-adjusted $P$ values were calculated separately for the cognitive and rhythmic outcome families. The effect size $d_{ppc2}$ represents the between-group difference in pre–post change standardized by the pooled baseline standard deviation. T1 = baseline; T2 = post-intervention for the intervention group and post-waiting period for the waitlist control group; ANT = Attention Network Test; BAT = Beat Alignment Test; CI = confidence interval; CV = coefficient of variation; IG = intervention group; ITI = inter-tap interval; SE = standard error; TAP = Test of Attentional Performance; TMT = Trail Making Test; WCG = waitlist control group; WMS-R = Wechsler Memory Scale–Revised. *$P < .05$.

**Supplementary Table 2. Sensitivity analyses of randomized intervention effects after exclusion of influential cases**

| Outcome | Excluded IDs | N | $b$ (SE) | 95% CI | $P_{uncorr}$ | $P_{Holm}$ | $d_{ppc2}$ |
|---|---|---|---|---|---|---|---|
| ANT Conflict effect | 03, 06, 66 | 63 | -0.02 (0.02) | [-0.06, 0.01] | .160 | .641 | -0.29 |
| TAP Incompatibility effect | 25, 37, 57, 66 | 61 | -0.02 (0.02) | [-0.07, 0.03] | .373 | 1.000 | -0.16 |
| TMT Flexibility index | 09, 57, 58, 62 | 62 | 0.13 (0.16) | [-0.20, 0.46] | .429 | 1.000 | 0.18 |
| WMS-R Backward span | 11, 12, 31 | 63 | 0.03 (0.46) | [-0.89, 0.95] | .942 | 1.000 | -0.07 |
| BAT, $d'$ | 15, 63 | 64 | -0.01 (0.16) | [-0.34, 0.31] | .929 | .929 | -0.01 |
| Paced tapping, Vector length logit | 04, 11, 28, 32, 39, 41, 63 | 59 | 0.37 (0.12) | [0.14, 0.61] | .002 | .004** | 0.52 |
| Continuation tapping, CV of ITI | 19, 40, 49, 54 | 62 | -0.01 (0.00) | [-0.02, 0.00] | < .001 | .002** | -0.70 |

Influential participants were identified separately for each outcome using participant-level Cook's distance, calculated with a cutoff of 4/N. Models were refitted after excluding participants exceeding this cutoff. The regression coefficients, standard errors, 95% confidence intervals and $P$ values refer to the group × time interaction. Holm-adjusted $P$ values were calculated separately for the cognitive and rhythmic outcome families. The effect size $d_{ppc2}$ represents the between-group difference in pre–post change standardized by the pooled baseline standard deviation. ANT = Attention Network Test; BAT = Beat Alignment Test; CI = confidence interval; CV = coefficient of variation; ITI = inter-tap interval; N = number of participants included in the refitted model; SE = standard error; TAP = Test of Attentional Performance; TMT = Trail Making Test; WMS-R = Wechsler Memory Scale–Revised. **$P < 0.01$.

**Supplementary Table 3. Randomized intervention effects on patient-reported outcomes in the intention-to-treat sample**

| Outcome | Group | T1, mean (SD) | T2, mean (SD) | $b$ (SE) | 95% CI | $P_{uncorr}$ | $d_{ppc2}$ |
|---|---|---|---|---|---|---|---|
| Subjective concentration | IG | 2.69 (0.61) | 2.67 (0.70) | -0.01 (0.11) | [-0.22, 0.21] | .962 | 0.04 |
| | WCG | 2.75 (0.73) | 2.70 (0.68) | | | | |
| Subjective executive functions | IG | 2.45 (0.52) | 2.45 (0.53) | 0.17 (0.10) | [-0.03, 0.37] | .095 | 0.34 |
| | WCG | 2.46 (0.55) | 2.28 (0.55) | | | | |
| Subjective well-being / energy | IG | 2.44 (0.63) | 2.48 (0.76) | 0.08 (0.14) | [-0.19, 0.36] | .547 | 0.14 |
| | WCG | 2.54 (0.66) | 2.49 (0.75) | | | | |
| Subjective quality of life | IG | 2.62 (0.80) | 2.70 (0.82) | 0.19 (0.17) | [-0.14, 0.53] | .252 | 0.27 |
| | WCG | 2.78 (0.69) | 2.66 (0.94) | | | | |

T1 and T2 values are presented as observed mean (SD). All patient-reported outcomes were rated on 5-point Likert scales. The regression coefficients, standard errors, 95% confidence intervals and $P$ values refer to the group × time interaction in the linear mixed-effects models. $P$ values are unadjusted. The effect size $d_{ppc2}$ represents the between-group difference in pre–post change standardized by the pooled baseline standard deviation. T1 = baseline; T2 = post-intervention for the intervention group and post-waiting period for the waitlist control group; CI = confidence interval; IG = intervention group; SE = standard error; WCG = waitlist control group.

**Supplementary Table 4. Randomized intervention effects on exploratory control measures in the intention-to-treat sample**

| Outcome | Group | T1, mean (SD) | T2, mean (SD) | $b$ (SE) | 95% CI | $P_{\text{uncorr}}$ | $d_{\text{ppc2}}$ |
|---|---|---|---|---|---|---|---|
| ANT Alerting effect | IG | 0.04 (0.05) | 0.05 (0.05) | 0.00 (0.02) | [-0.03, 0.03] | .785 | -0.08 |
| | WCG | 0.05 (0.05) | 0.06 (0.06) | | | | |
| ANT Orienting effect | IG | 0.06 (0.07) | 0.08 (0.06) | 0.01 (0.02) | [-0.02, 0.05] | .411 | 0.22 |
| | WCG | 0.06 (0.06) | 0.06 (0.06) | | | | |
| TMT-A Speed | IG | 42.59 (29.63) | 38.24 (16.19) | -2.64 (4.02) | [-10.67, 5.40] | .515 | -0.09 |
| | WCG | 45.91 (21.66) | 43.90 (23.03) | | | | |
| WMS-R Forward span | IG | 14.71 (2.47) | 14.85 (2.36) | -0.89 (0.58) | [-2.05, 0.28] | .135 | -0.33 |
| | WCG | 13.19 (3.02) | 14.23 (3.15) | | | | |

T1 and T2 values are presented as observed mean (SD). These exploratory analyses examined cognitive measures expected to remain relatively stable across both groups. The regression coefficients, standard errors, 95% confidence intervals and $P$ values refer to the group × time interaction in the linear mixed-effects models. $P$ values are unadjusted. The effect size $d_{\text{ppc2}}$ represents the between-group difference in pre–post change standardized by the pooled baseline standard deviation. T1 = baseline; T2 = post-intervention for the intervention group and post-waiting period for the waitlist control group; ANT = Attention Network Test; CI = confidence interval; IG = intervention group; SE = standard error; TMT = Trail Making Test; WCG = waitlist control group; WMS-R = Wechsler Memory Scale–Revised.

**Supplementary Table 5. Sensitivity analyses of pooled longitudinal changes after exclusion of influential cases**

| | | | Pre vs. Post | | | | | Pre vs. FU | | | | |
|---|---|---|---|---|---|---|---|---|---|---|---|---|
| **Outcome** | **Excluded ID(s)** | **N** | $b$ **(SE)** | **95% CI** | $P_{\text{uncor}}$ | $P_{Holm}$ | $d_{\text{within}}$ | $b$ **(SE)** | **95% CI** | $P_{\text{uncor}}$ | $P_{Holm}$ | $d_{\text{within}}$ |
| ANT Conflict effect | 03, 06, 66 | 62 | -0.02 (0.01) | [-0.04, -0.01] | .008 | .033* | -0.36 | -0.04 (0.01) | [-0.05, -0.02] | < .001 | < .001*** | -0.45 |
| TAP Incompatibility effect | 25, 49 | 62 | -0.02 (0.01) | [-0.04, 0.01] | .153 | .459 | -0.17 | -0.02 (0.01) | [-0.05, 0.00] | .066 | .197 | -0.25 |
| TMT Flexibility index | 09, 38, 58, 62 | 61 | 0.02 (0.08) | [-0.15, 0.18] | .850 | 1.000 | 0.02 | 0.15 (0.09) | [-0.02, 0.32] | .084 | .197 | 0.21 |
| WMS-R Backward span | none | 65 | 0.12 (0.29) | [-0.46, 0.70] | .686 | 1.000 | 0.07 | 0.55 (0.29) | [-0.04, 1.13] | .066 | .197 | 0.25 |
| BAT, $d'$ | 15, 52 | 63 | 0.13 (0.08) | [-0.03, 0.28] | .102 | .102 | 0.20 | 0.19 (0.08) | [0.03, 0.34] | .020 | .020* | 0.31 |
| Paced tapping, Vector length logit | 11, 39, 51 | 62 | 0.42 (0.08) | [0.26, 0.58] | < .001 | < .001*** | 0.55 | 0.46 (0.08) | [0.30, 0.63] | < .001 | < .001*** | 0.75 |
| Continuation tapping, CV of ITI | 19, 40, 49, 54 | 61 | -0.01 (0.00) | [-0.01, -0.01] | < .001 | < .001*** | -0.84 | -0.01 (0.00) | [-0.01, 0.00] | < .001 | < .001*** | -0.51 |

Influential participants were identified separately for each outcome using participant-level Cook’s distance with a cutoff of 4/N, where N was the number of participants included in the respective influence analysis. Models were refitted after excluding participants exceeding this cutoff. The regression coefficients, standard errors, 95% confidence intervals and $P$ values refer to the pre-training versus post-training and pre-training versus 3-month follow-up contrasts. Holm-adjusted $P$ values were calculated separately for the cognitive and rhythmic outcome families and for each contrast. The effect size $d_{\text{within}}$ represents the standardized within-participant change for the respective contrast. Pooled pre-training assessments comprise IG T1 and WCG T2, pooled post-training assessments comprise IG T2 and WCG T3, and follow-up assessments comprise IG T3 and WCG T4. ANT = Attention Network Test; BAT = Beat Alignment Test; CI = confidence interval; CV = coefficient of variation; FU = follow-up; IG = intervention group; ITI = inter-tap interval; N = number of participants included in the refitted model; SE = standard error; TAP = Test of Attentional Performance; TMT = Trail Making Test; WCG = waitlist control group; WMS-R = Wechsler Memory Scale–Revised. *$P < .05$; **$P < .01$; ***$P < .001$.

**Supplementary Table 6. Pooled longitudinal changes in patient-reported outcomes**

| | Pre pooled | Post pooled | 3-month FU | Pre vs. Post | | | | Pre vs. FU | | | |
|---|---|---|---|---|---|---|---|---|---|---|---|
| **Outcome** | **mean (SD)** | **mean (SD)** | **mean (SD)** | **$b$ (SE)** | **95% CI** | $P_{uncor}$ | $d_{within}$ | **$b$ (SE)** | **95% CI** | $P_{uncor}$ | $d_{within}$ |
| Subjective concentration | 2.70 (0.64) | 2.64 (0.70) | 2.64 (0.79) | -0.07 (0.06) | [-0.18, 0.05] | .255 | -0.16 | -0.06 (0.06) | [-0.18, 0.05] | .274 | -0.15 |
| Subjective executive functions | 2.37 (0.54) | 2.38 (0.55) | 2.34 (0.64) | 0.00 (0.06) | [-0.11, 0.11] | .973 | -0.01 | -0.04 (0.06) | [-0.15, 0.08] | .530 | -0.09 |
| Subjective well-being / energy | 2.46 (0.69) | 2.49 (0.75) | 2.49 (0.85) | 0.03 (0.06) | [-0.09, 0.16] | .621 | 0.06 | 0.02 (0.06) | [-0.11, 0.14] | .789 | 0.01 |
| Subjective quality of life | 2.64 (0.86) | 2.67 (0.79) | 2.50 (0.74) | 0.02 (0.08) | [-0.13, 0.18] | .788 | 0.02 | -0.14 (0.08) | [-0.29, 0.02] | .087 | -0.20 |

Pre-training, post-training and 3-month follow-up values are presented as observed mean (SD). All patient-reported outcomes were rated on 5-point Likert scales. Pooled pre-training assessments comprise IG T1 and WCG T2, pooled post-training assessments comprise IG T2 and WCG T3, and follow-up assessments comprise IG T3 and WCG T4. The regression coefficients, standard errors, 95% confidence intervals and $P$ values refer to the pre-training versus post-training and pre-training versus 3-month follow-up contrasts in the linear mixed-effects models. $P$ values are unadjusted. The effect size $d_{within}$ represents the standardized within-participant change for the respective contrast. CI = confidence interval; FU = follow-up; IG = intervention group; SE = standard error; WCG = waitlist control group.

**Supplementary Table 7. Pooled longitudinal changes in exploratory control measures**

| | Pre pooled | Post pooled | 3-month FU | Pre vs. Post | | | | Pre vs. FU | | | |
|---|---|---|---|---|---|---|---|---|---|---|---|
| **Outcome** | **mean (SD)** | **mean (SD)** | **mean (SD)** | **$b$ (SE)** | **95% CI** | $P_{uncor}$ | $d_{within}$ | **$b$ (SE)** | **95% CI** | $P_{uncor}$ | $d_{within}$ |
| ANT Alerting effect | 0.05 (0.05) | 0.07 (0.06) | 0.07 (0.06) | 0.02 (0.01) | [0.00, 0.03] | .020 | 0.28 | 0.01 (0.01) | [0.00, 0.03] | .127 | 0.18 |
| ANT Orienting effect | 0.06 (0.06) | 0.08 (0.06) | 0.07 (0.06) | 0.01 (0.01) | [0.00, 0.03] | .109 | 0.20 | 0.01 (0.01) | [-0.01, 0.03] | .291 | 0.13 |
| TMT-A Speed | 43.22 (26.49) | 38.19 (16.05) | 36.52 (17.68) | -5.13 (1.96) | [-9.01, -1.25] | .010 | -0.31 | -6.95 (1.97) | [-10.85, -3.05] | < .001 | -0.39 |
| WMS-R Forward span | 14.48 (2.80) | 14.72 (2.81) | 14.97 (2.89) | 0.24 (0.29) | [-0.34, 0.81] | .418 | 0.09 | 0.46 (0.29) | [-0.12, 1.04] | .119 | 0.21 |

Pre-training, post-training and 3-month follow-up values are presented as observed mean (SD). These exploratory analyses examined cognitive measures expected to remain relatively stable over time. Pooled pre-training assessments comprise IG T1 and WCG T2, pooled post-training assessments comprise IG T2 and WCG T3, and follow-up assessments comprise IG T3 and WCG T4. The regression coefficients, standard errors, 95% confidence intervals and $P$ values refer to the pre-training versus post-training and pre-training versus 3-month follow-up contrasts in the linear mixed-effects models. $P$ values are unadjusted. The effect size $d_{within}$ represents the standardized within-participant change for the respective contrast. ANT = Attention Network Test; CI = confidence interval; FU = follow-up; IG = intervention group; SE = standard error; TMT = Trail Making Test; WCG = waitlist control group; WMS-R = Wechsler Memory Scale–Revised.

**Supplementary Table 8. Exploratory moderator analyses of pooled longitudinal changes**

| Outcome / Moderator | Delta AIC | Delta BIC | Contrast | $b$ (SE) | 95% CI | $P_{uncorr}$ | $P_{Holm}$ |
|---|---|---|---|---|---|---|---|
| **ANT Conflict effect** | | | | | | | |
| Age | 3.35 | 13.12 | Pre–Post | -0.01 (0.01) | [-0.03, 0.01] | .245 | 1.000 |
| | | | Pre–FU | -0.01 (0.01) | [-0.03, 0.01] | .527 | 1.000 |
| Time since injury, log | 3.63 | 13.41 | Pre–Post | 0.01 (0.01) | [-0.01, 0.03] | .453 | 1.000 |
| | | | Pre–FU | 0.00 (0.01) | [-0.02, 0.02] | .669 | 1.000 |
| Video gaming history | 4.02 | 13.79 | Pre–Post | 0.01 (0.01) | [-0.01, 0.03] | .214 | 1.000 |
| | | | Pre–FU | 0.01 (0.01) | [-0.01, 0.03] | .370 | 1.000 |
| Gold-MSI, General sophistication | 1.13 | 10.90 | Pre–Post | -0.01 (0.01) | [-0.03, 0.01] | .198 | 1.000 |
| | | | Pre–FU | -0.02 (0.01) | [-0.04, 0.00] | .029 | .442 |
| Training acceptability composite score | 5.38 | 15.14 | Pre–Post | 0.00 (0.01) | [-0.02, 0.02] | .721 | 1.000 |
| | | | Pre–FU | 0.00 (0.01) | [-0.02, 0.02] | .995 | 1.000 |
| Cumulative training time | -1.09 | 8.63 | Pre–Post | 0.00 (0.01) | [-0.02, 0.02] | .905 | 1.000 |
| | | | Pre–FU | 0.01 (0.01) | [-0.01, 0.03] | .224 | 1.000 |
| Lesion load, diameter of sphere | 0.12 | 9.74 | Pre–Post | -0.02 (0.01) | [-0.04, 0.00] | .091 | 1.000 |
| | | | Pre–FU | -0.02 (0.01) | [-0.04, 0.00] | .036 | .494 |
| Salience/Ventral Attention NDS, log | 4.46 | 14.09 | Pre–Post | -0.01 (0.01) | [-0.03, 0.01] | .396 | 1.000 |
| | | | Pre–FU | 0.00 (0.01) | [-0.02, 0.02] | .893 | 1.000 |
| Dorsal Attention NDS, log | -11.07 | -1.44 | Pre–Post | -0.04 (0.01) | [-0.06, -0.02] | < .001 | .002** |
| | | | Pre–FU | -0.03 (0.01) | [-0.05, -0.01] | .003 | .041* |
| Control NDS, log | -2.28 | 7.35 | Pre–Post | -0.02 (0.01) | [-0.04, 0.00] | .024 | .359 |
| | | | Pre–FU | -0.02 (0.01) | [-0.04, 0.00] | .035 | .494 |
| Default Mode NDS, log | 3.47 | 13.10 | Pre–Post | 0.00 (0.01) | [-0.02, 0.02] | .846 | 1.000 |
| | | | Pre–FU | 0.00 (0.01) | [-0.02, 0.02] | .662 | 1.000 |
| Somatomotor NDS, log | 3.88 | 13.51 | Pre–Post | -0.01 (0.01) | [-0.03, 0.01] | .298 | 1.000 |
| | | | Pre–FU | 0.00 (0.01) | [-0.02, 0.02] | .874 | 1.000 |
| Globus Pallidus NDS, log | 5.38 | 15.01 | Pre–Post | -0.01 (0.01) | [-0.03, 0.01] | .445 | 1.000 |
| | | | Pre–FU | 0.00 (0.01) | [-0.02, 0.02] | .802 | 1.000 |
| Thalamus NDS, log | 1.29 | 10.92 | Pre–Post | 0.01 (0.01) | [-0.01, 0.03] | .281 | 1.000 |
| | | | Pre–FU | 0.01 (0.01) | [-0.01, 0.03] | .157 | 1.000 |

| Outcome / Moderator | Delta AIC | Delta BIC | Contrast | *b* (SE) | 95% CI | $P_{uncorr}$ | $P_{Holm}$ |
|---|---|---|---|---|---|---|---|
| Putamen NDS, log | 5.40 | 15.03 | Pre–Post | -0.01 (0.01) | [-0.03, 0.01] | .551 | 1.000 |
| | | | Pre–FU | 0.00 (0.01) | [-0.02, 0.02] | .921 | 1.000 |
| Caudate NDS, log | 5.22 | 14.85 | Pre–Post | 0.00 (0.01) | [-0.02, 0.02] | .689 | 1.000 |
| | | | Pre–FU | 0.00 (0.01) | [-0.02, 0.01] | .629 | 1.000 |
| **TAP Incompatibility effect** | | | | | | | |
| Age | 0.12 | 9.84 | Pre–Post | 0.01 (0.01) | [-0.02, 0.03] | .682 | 1.000 |
| | | | Pre–FU | -0.02 (0.01) | [-0.04, 0.01] | .237 | 1.000 |
| Time since injury, log | 2.00 | 11.72 | Pre–Post | 0.00 (0.01) | [-0.02, 0.03] | .810 | 1.000 |
| | | | Pre–FU | 0.02 (0.01) | [-0.01, 0.05] | .196 | 1.000 |
| Video gaming history | -2.22 | 7.51 | Pre–Post | -0.02 (0.01) | [-0.05, 0.01] | .113 | 1.000 |
| | | | Pre–FU | 0.00 (0.01) | [-0.02, 0.03] | .734 | 1.000 |
| Gold-MSI, General sophistication | 2.32 | 12.05 | Pre–Post | 0.01 (0.01) | [-0.02, 0.03] | .713 | 1.000 |
| | | | Pre–FU | 0.02 (0.01) | [-0.01, 0.05] | .205 | 1.000 |
| Training acceptability composite score | 2.11 | 11.82 | Pre–Post | 0.02 (0.01) | [0.00, 0.05] | .092 | 1.000 |
| | | | Pre–FU | 0.00 (0.02) | [-0.04, 0.03] | .848 | 1.000 |
| Cumulative training time | 2.85 | 12.53 | Pre–Post | 0.01 (0.01) | [-0.02, 0.04] | .555 | 1.000 |
| | | | Pre–FU | 0.02 (0.01) | [0.00, 0.05] | .084 | 1.000 |
| Lesion load, diameter of sphere | 1.49 | 11.06 | Pre–Post | 0.00 (0.01) | [-0.03, 0.03] | .949 | 1.000 |
| | | | Pre–FU | 0.01 (0.01) | [-0.01, 0.04] | .324 | 1.000 |
| Salience/Ventral Attention NDS, log | 1.64 | 11.22 | Pre–Post | -0.01 (0.01) | [-0.04, 0.02] | .594 | 1.000 |
| | | | Pre–FU | 0.01 (0.01) | [-0.02, 0.04] | .470 | 1.000 |
| Dorsal Attention NDS, log | -0.17 | 9.41 | Pre–Post | -0.01 (0.01) | [-0.04, 0.02] | .369 | 1.000 |
| | | | Pre–FU | 0.00 (0.01) | [-0.03, 0.03] | .973 | 1.000 |
| Control NDS, log | 1.98 | 11.56 | Pre–Post | -0.02 (0.01) | [-0.04, 0.01] | .229 | 1.000 |
| | | | Pre–FU | 0.01 (0.01) | [-0.02, 0.04] | .556 | 1.000 |
| Default Mode NDS, log | 5.02 | 14.60 | Pre–Post | 0.00 (0.01) | [-0.03, 0.03] | .925 | 1.000 |
| | | | Pre–FU | 0.01 (0.01) | [-0.02, 0.04] | .556 | 1.000 |
| Somatomotor NDS, log | -1.47 | 8.11 | Pre–Post | 0.00 (0.01) | [-0.03, 0.02] | .790 | 1.000 |
| | | | Pre–FU | 0.01 (0.01) | [-0.02, 0.04] | .648 | 1.000 |
| Globus Pallidus NDS, log | 5.72 | 15.30 | Pre–Post | 0.00 (0.01) | [-0.03, 0.03] | .998 | 1.000 |
| | | | Pre–FU | 0.00 (0.01) | [-0.03, 0.03] | .958 | 1.000 |

| Outcome / Moderator | Delta AIC | Delta BIC | Contrast | *b* (SE) | 95% CI | $P_{uncorr}$ | $P_{Holm}$ |
|---|---|---|---|---|---|---|---|
| Thalamus NDS, log | 3.81 | 13.39 | Pre–Post | 0.00 (0.01) | [-0.02, 0.03] | .814 | 1.000 |
| | | | Pre–FU | -0.01 (0.01) | [-0.04, 0.02] | .466 | 1.000 |
| Putamen NDS, log | 5.77 | 15.35 | Pre–Post | 0.00 (0.01) | [-0.03, 0.03] | .916 | 1.000 |
| | | | Pre–FU | 0.00 (0.01) | [-0.03, 0.03] | .949 | 1.000 |
| Caudate NDS, log | 3.90 | 13.48 | Pre–Post | 0.00 (0.01) | [-0.02, 0.03] | .826 | 1.000 |
| | | | Pre–FU | 0.01 (0.01) | [-0.02, 0.04] | .416 | 1.000 |
| **TMT Flexibility index** | | | | | | | |
| Age | -3.15 | 6.62 | Pre–Post | 0.22 (0.13) | [-0.04, 0.47] | .091 | 1.000 |
| | | | Pre–FU | 0.06 (0.13) | [-0.20, 0.31] | .654 | 1.000 |
| Time since injury, log | 5.22 | 14.99 | Pre–Post | 0.10 (0.13) | [-0.15, 0.36] | .425 | 1.000 |
| | | | Pre–FU | 0.08 (0.13) | [-0.18, 0.34] | .550 | 1.000 |
| Video gaming history | 1.32 | 11.09 | Pre–Post | -0.13 (0.14) | [-0.40, 0.13] | .327 | 1.000 |
| | | | Pre–FU | -0.03 (0.14) | [-0.30, 0.24] | .814 | 1.000 |
| Gold-MSI, General sophistication | 5.17 | 14.94 | Pre–Post | 0.08 (0.13) | [-0.18, 0.34] | .535 | 1.000 |
| | | | Pre–FU | 0.03 (0.13) | [-0.23, 0.29] | .828 | 1.000 |
| Training acceptability composite score | 4.32 | 14.08 | Pre–Post | -0.03 (0.13) | [-0.29, 0.23] | .821 | 1.000 |
| | | | Pre–FU | 0.03 (0.15) | [-0.27, 0.34] | .836 | 1.000 |
| Cumulative training time | 4.59 | 14.32 | Pre–Post | 0.16 (0.14) | [-0.11, 0.43] | .238 | 1.000 |
| | | | Pre–FU | 0.07 (0.14) | [-0.20, 0.34] | .604 | 1.000 |
| Lesion load, diameter of sphere | 5.81 | 15.43 | Pre–Post | 0.01 (0.14) | [-0.26, 0.28] | .919 | 1.000 |
| | | | Pre–FU | 0.06 (0.14) | [-0.21, 0.33] | .675 | 1.000 |
| Salience/Ventral Attention NDS, log | -0.29 | 9.34 | Pre–Post | 0.09 (0.14) | [-0.18, 0.36] | .525 | 1.000 |
| | | | Pre–FU | 0.00 (0.14) | [-0.27, 0.28] | .984 | 1.000 |
| Dorsal Attention NDS, log | 2.91 | 12.53 | Pre–Post | 0.10 (0.14) | [-0.18, 0.37] | .490 | 1.000 |
| | | | Pre–FU | 0.02 (0.14) | [-0.25, 0.29] | .874 | 1.000 |
| Control NDS, log | -0.70 | 8.93 | Pre–Post | -0.01 (0.14) | [-0.28, 0.25] | .922 | 1.000 |
| | | | Pre–FU | -0.09 (0.14) | [-0.35, 0.18] | .530 | 1.000 |
| Default Mode NDS, log | 5.79 | 15.42 | Pre–Post | 0.04 (0.14) | [-0.23, 0.31] | .756 | 1.000 |
| | | | Pre–FU | 0.05 (0.14) | [-0.22, 0.33] | .706 | 1.000 |
| Somatomotor NDS, log | 4.27 | 13.90 | Pre–Post | 0.14 (0.14) | [-0.13, 0.42] | .304 | 1.000 |
| | | | Pre–FU | 0.14 (0.14) | [-0.13, 0.42] | .307 | 1.000 |

| Outcome / Moderator | Delta AIC | Delta BIC | Contrast | $b$ (SE) | 95% CI | $P_{uncorr}$ | $P_{Holm}$ |
|---|---|---|---|---|---|---|---|
| Globus Pallidus NDS, log | 4.35 | 13.97 | Pre–Post | -0.01 (0.14) | [-0.28, 0.26] | .935 | 1.000 |
| | | | Pre–FU | 0.01 (0.14) | [-0.26, 0.28] | .925 | 1.000 |
| Thalamus NDS, log | 5.88 | 15.51 | Pre–Post | 0.01 (0.14) | [-0.26, 0.28] | .964 | 1.000 |
| | | | Pre–FU | 0.03 (0.14) | [-0.24, 0.30] | .847 | 1.000 |
| Putamen NDS, log | 4.52 | 14.15 | Pre–Post | -0.03 (0.14) | [-0.31, 0.24] | .813 | 1.000 |
| | | | Pre–FU | 0.03 (0.14) | [-0.24, 0.31] | .813 | 1.000 |
| Caudate NDS, log | 3.95 | 13.58 | Pre–Post | -0.17 (0.13) | [-0.44, 0.10] | .214 | 1.000 |
| | | | Pre–FU | -0.08 (0.14) | [-0.35, 0.18] | .538 | 1.000 |
| **WMS-R Backward span** | | | | | | | |
| Age | -2.15 | 7.62 | Pre–Post | -0.11 (0.29) | [-0.68, 0.46] | .702 | 1.000 |
| | | | Pre–FU | -0.43 (0.29) | [-1.00, 0.15] | .144 | 1.000 |
| Time since injury, log | 3.70 | 13.48 | Pre–Post | -0.01 (0.29) | [-0.59, 0.56] | .960 | 1.000 |
| | | | Pre–FU | -0.39 (0.29) | [-0.97, 0.19] | .182 | 1.000 |
| Video gaming history | 1.79 | 11.56 | Pre–Post | 0.05 (0.31) | [-0.55, 0.66] | .863 | 1.000 |
| | | | Pre–FU | 0.09 (0.31) | [-0.52, 0.69] | .778 | 1.000 |
| Gold-MSI, General sophistication | 3.73 | 13.50 | Pre–Post | -0.03 (0.29) | [-0.61, 0.55] | .920 | 1.000 |
| | | | Pre–FU | -0.06 (0.29) | [-0.64, 0.52] | .828 | 1.000 |
| Training acceptability composite score | 5.60 | 15.35 | Pre–Post | 0.15 (0.29) | [-0.43, 0.73] | .609 | 1.000 |
| | | | Pre–FU | 0.02 (0.35) | [-0.67, 0.70] | .958 | 1.000 |
| Cumulative training time | 3.89 | 13.62 | Pre–Post | 0.39 (0.30) | [-0.21, 0.99] | .203 | 1.000 |
| | | | Pre–FU | 0.01 (0.30) | [-0.59, 0.61] | .968 | 1.000 |
| Lesion load, diameter of sphere | 4.67 | 14.30 | Pre–Post | 0.16 (0.30) | [-0.43, 0.75] | .590 | 1.000 |
| | | | Pre–FU | -0.14 (0.30) | [-0.74, 0.45] | .639 | 1.000 |
| Salience/Ventral Attention NDS, log | 3.68 | 13.31 | Pre–Post | 0.26 (0.30) | [-0.33, 0.86] | .380 | 1.000 |
| | | | Pre–FU | -0.19 (0.30) | [-0.79, 0.40] | .521 | 1.000 |
| Dorsal Attention NDS, log | 0.56 | 10.18 | Pre–Post | 0.11 (0.30) | [-0.49, 0.71] | .714 | 1.000 |
| | | | Pre–FU | -0.28 (0.30) | [-0.87, 0.32] | .364 | 1.000 |
| Control NDS, log | 4.28 | 13.91 | Pre–Post | 0.29 (0.30) | [-0.30, 0.88] | .334 | 1.000 |
| | | | Pre–FU | -0.04 (0.30) | [-0.63, 0.54] | .883 | 1.000 |
| Default Mode NDS, log | 2.09 | 11.72 | Pre–Post | 0.33 (0.30) | [-0.26, 0.93] | .272 | 1.000 |
| | | | Pre–FU | 0.08 (0.30) | [-0.52, 0.68] | .792 | 1.000 |

| **Outcome / Moderator** | **Delta AIC** | **Delta BIC** | **Contrast** | ***b* (SE)** | **95% CI** | $P_{uncorr}$ | $P_{Holm}$ |
|---|---|---|---|---|---|---|---|
| Somatomotor NDS, log | 2.85 | 12.47 | Pre–Post | 0.35 (0.30) | [-0.24, 0.95] | .243 | 1.000 |
| | | | Pre–FU | -0.18 (0.30) | [-0.78, 0.42] | .560 | 1.000 |
| Globus Pallidus NDS, log | 2.86 | 12.49 | Pre–Post | -0.48 (0.30) | [-1.07, 0.10] | .105 | 1.000 |
| | | | Pre–FU | -0.12 (0.30) | [-0.71, 0.47] | .679 | 1.000 |
| Thalamus NDS, log | 5.18 | 14.81 | Pre–Post | -0.25 (0.30) | [-0.84, 0.34] | .395 | 1.000 |
| | | | Pre–FU | -0.17 (0.30) | [-0.76, 0.42] | .575 | 1.000 |
| Putamen NDS, log | 4.09 | 13.72 | Pre–Post | -0.41 (0.30) | [-1.00, 0.19] | .178 | 1.000 |
| | | | Pre–FU | -0.13 (0.30) | [-0.73, 0.47] | .660 | 1.000 |
| Caudate NDS, log | 4.25 | 13.88 | Pre–Post | -0.28 (0.30) | [-0.87, 0.31] | .347 | 1.000 |
| | | | Pre–FU | 0.07 (0.30) | [-0.52, 0.66] | .819 | 1.000 |
| **BAT, d′** | | | | | | | |
| Age | 2.39 | 12.16 | Pre–Post | 0.16 (0.08) | [-0.01, 0.32] | .064 | .770 |
| | | | Pre–FU | 0.05 (0.08) | [-0.12, 0.22] | .554 | 1.000 |
| Time since injury, log | 4.11 | 13.89 | Pre–Post | 0.01 (0.08) | [-0.16, 0.18] | .906 | 1.000 |
| | | | Pre–FU | -0.09 (0.09) | [-0.26, 0.08] | .280 | 1.000 |
| Video gaming history | 5.66 | 15.43 | Pre–Post | 0.01 (0.09) | [-0.17, 0.18] | .943 | 1.000 |
| | | | Pre–FU | -0.03 (0.09) | [-0.21, 0.14] | .714 | 1.000 |
| Gold-MSI, General sophistication | 5.76 | 15.53 | Pre–Post | -0.01 (0.09) | [-0.17, 0.16] | .949 | 1.000 |
| | | | Pre–FU | -0.02 (0.09) | [-0.19, 0.14] | .777 | 1.000 |
| Training acceptability composite score | -5.92 | 3.84 | Pre–Post | 0.17 (0.08) | [0.00, 0.34] | .046 | .645 |
| | | | Pre–FU | 0.22 (0.10) | [0.02, 0.42] | .028 | .444 |
| Cumulative training time | 1.35 | 11.07 | Pre–Post | 0.11 (0.09) | [-0.06, 0.29] | .209 | 1.000 |
| | | | Pre–FU | 0.04 (0.09) | [-0.14, 0.22] | .657 | 1.000 |
| Lesion load, diameter of sphere | -3.93 | 5.70 | Pre–Post | -0.17 (0.09) | [-0.34, 0.00] | .056 | .728 |
| | | | Pre–FU | -0.08 (0.09) | [-0.25, 0.09] | .363 | 1.000 |
| Salience/Ventral Attention NDS, log | 0.80 | 10.43 | Pre–Post | -0.10 (0.09) | [-0.27, 0.07] | .257 | 1.000 |
| | | | Pre–FU | -0.03 (0.09) | [-0.20, 0.15] | .764 | 1.000 |
| Dorsal Attention NDS, log | 4.94 | 14.57 | Pre–Post | 0.08 (0.09) | [-0.10, 0.26] | .369 | 1.000 |
| | | | Pre–FU | 0.08 (0.09) | [-0.10, 0.25] | .383 | 1.000 |
| Control NDS, log | 4.58 | 14.20 | Pre–Post | 0.02 (0.09) | [-0.15, 0.20] | .788 | 1.000 |
| | | | Pre–FU | 0.03 (0.09) | [-0.15, 0.20] | .767 | 1.000 |

| **Outcome / Moderator** | **Delta AIC** | **Delta BIC** | **Contrast** | ***b* (SE)** | **95% CI** | $P_{uncorr}$ | $P_{Holm}$ |
| --- | --- | --- | --- | --- | --- | --- | --- |
| Default Mode NDS, log | -0.63 | 9.00 | Pre–Post | -0.11 (0.09) | [-0.29, 0.06] | .212 | 1.000 |
| | | | Pre–FU | -0.04 (0.09) | [-0.22, 0.13] | .618 | 1.000 |
| Somatomotor NDS, log | -1.96 | 7.67 | Pre–Post | -0.14 (0.09) | [-0.31, 0.04] | .119 | 1.000 |
| | | | Pre–FU | -0.01 (0.09) | [-0.19, 0.17] | .922 | 1.000 |
| Globus Pallidus NDS, log | -1.31 | 8.32 | Pre–Post | -0.22 (0.09) | [-0.39, -0.06] | .010 | .144 |
| | | | Pre–FU | -0.06 (0.09) | [-0.23, 0.10] | .452 | 1.000 |
| Thalamus NDS, log | 4.25 | 13.88 | Pre–Post | -0.08 (0.09) | [-0.25, 0.10] | .391 | 1.000 |
| | | | Pre–FU | -0.06 (0.09) | [-0.23, 0.12] | .514 | 1.000 |
| Putamen NDS, log | -3.15 | 6.48 | Pre–Post | -0.26 (0.09) | [-0.42, -0.09] | .004 | .056 |
| | | | Pre–FU | -0.08 (0.09) | [-0.25, 0.09] | .337 | 1.000 |
| Caudate NDS, log | 3.91 | 13.54 | Pre–Post | -0.09 (0.09) | [-0.26, 0.08] | .289 | 1.000 |
| | | | Pre–FU | -0.09 (0.09) | [-0.26, 0.09] | .326 | 1.000 |
| **Paced tapping, Vector length logit** | | | | | | | |
| Age | -6.16 | 3.61 | Pre–Post | -0.27 (0.10) | [-0.47, -0.08] | .005 | .080 |
| | | | Pre–FU | -0.20 (0.10) | [-0.39, -0.01] | .042 | .627 |
| Time since injury, log | 3.47 | 13.24 | Pre–Post | 0.07 (0.10) | [-0.12, 0.27] | .470 | 1.000 |
| | | | Pre–FU | -0.08 (0.10) | [-0.27, 0.12] | .453 | 1.000 |
| Video gaming history | 4.19 | 13.96 | Pre–Post | 0.11 (0.10) | [-0.10, 0.31] | .315 | 1.000 |
| | | | Pre–FU | 0.09 (0.10) | [-0.12, 0.29] | .415 | 1.000 |
| Gold-MSI, General sophistication | 3.98 | 13.75 | Pre–Post | 0.04 (0.10) | [-0.16, 0.24] | .690 | 1.000 |
| | | | Pre–FU | 0.04 (0.10) | [-0.16, 0.24] | .691 | 1.000 |
| Training acceptability composite score | -3.98 | 5.78 | Pre–Post | 0.11 (0.10) | [-0.09, 0.31] | .295 | 1.000 |
| | | | Pre–FU | 0.13 (0.12) | [-0.11, 0.36] | .284 | 1.000 |
| Cumulative training time | -7.97 | 1.75 | Pre–Post | 0.35 (0.10) | [0.15, 0.55] | < .001 | .011* |
| | | | Pre–FU | 0.27 (0.10) | [0.07, 0.47] | .009 | .137 |
| Lesion load, diameter of sphere | -1.40 | 8.23 | Pre–Post | 0.02 (0.11) | [-0.19, 0.23] | .855 | 1.000 |
| | | | Pre–FU | 0.05 (0.11) | [-0.16, 0.26] | .635 | 1.000 |
| Salience/Ventral Attention NDS, log | 2.26 | 11.88 | Pre–Post | 0.04 (0.11) | [-0.17, 0.26] | .676 | 1.000 |
| | | | Pre–FU | 0.02 (0.11) | [-0.19, 0.23] | .874 | 1.000 |
| Dorsal Attention NDS, log | 5.45 | 15.08 | Pre–Post | -0.02 (0.11) | [-0.23, 0.19] | .855 | 1.000 |
| | | | Pre–FU | -0.02 (0.11) | [-0.23, 0.19] | .843 | 1.000 |

| **Outcome / Moderator** | **Delta AIC** | **Delta BIC** | **Contrast** | ***b* (SE)** | **95% CI** | $P_{uncorr}$ | $P_{Holm}$ |
| --- | --- | --- | --- | --- | --- | --- | --- |
| Control NDS, log | 3.56 | 13.19 | Pre–Post | 0.13 (0.10) | [-0.08, 0.34] | .220 | 1.000 |
| | | | Pre–FU | 0.10 (0.10) | [-0.11, 0.30] | .360 | 1.000 |
| Default Mode NDS, log | 2.82 | 12.45 | Pre–Post | 0.01 (0.11) | [-0.20, 0.22] | .944 | 1.000 |
| | | | Pre–FU | 0.06 (0.11) | [-0.15, 0.28] | .547 | 1.000 |
| Somatomotor NDS, log | -0.76 | 8.86 | Pre–Post | 0.05 (0.11) | [-0.16, 0.27] | .619 | 1.000 |
| | | | Pre–FU | 0.03 (0.11) | [-0.19, 0.24] | .791 | 1.000 |
| Globus Pallidus NDS, log | 5.76 | 15.39 | Pre–Post | -0.05 (0.11) | [-0.26, 0.16] | .629 | 1.000 |
| | | | Pre–FU | -0.02 (0.11) | [-0.23, 0.18] | .815 | 1.000 |
| Thalamus NDS, log | 5.02 | 14.65 | Pre–Post | -0.05 (0.10) | [-0.26, 0.16] | .653 | 1.000 |
| | | | Pre–FU | -0.07 (0.11) | [-0.27, 0.14] | .536 | 1.000 |
| Putamen NDS, log | 5.73 | 15.35 | Pre–Post | -0.03 (0.11) | [-0.24, 0.18] | .807 | 1.000 |
| | | | Pre–FU | -0.01 (0.11) | [-0.22, 0.21] | .954 | 1.000 |
| Caudate NDS, log | 5.58 | 15.21 | Pre–Post | 0.02 (0.10) | [-0.19, 0.23] | .852 | 1.000 |
| | | | Pre–FU | -0.02 (0.11) | [-0.23, 0.18] | .824 | 1.000 |
| **Continuation tapping, CV of ITI** | | | | | | | |
| Age | 4.30 | 14.07 | Pre–Post | 0.00 (0.00) | [-0.01, 0.00] | .433 | 1.000 |
| | | | Pre–FU | 0.00 (0.00) | [-0.01, 0.00] | .346 | 1.000 |
| Time since injury, log | -0.46 | 9.32 | Pre–Post | 0.01 (0.00) | [0.00, 0.02] | .033 | .526 |
| | | | Pre–FU | 0.01 (0.00) | [0.00, 0.02] | .068 | 1.000 |
| Video gaming history | 5.72 | 15.49 | Pre–Post | 0.00 (0.00) | [-0.01, 0.01] | .963 | 1.000 |
| | | | Pre–FU | 0.00 (0.00) | [-0.01, 0.01] | .735 | 1.000 |
| Gold-MSI, General sophistication | 3.57 | 13.34 | Pre–Post | 0.00 (0.00) | [-0.01, 0.01] | .674 | 1.000 |
| | | | Pre–FU | 0.00 (0.00) | [-0.01, 0.01] | .963 | 1.000 |
| Training acceptability composite score | 0.60 | 10.36 | Pre–Post | 0.01 (0.00) | [0.00, 0.01] | .178 | 1.000 |
| | | | Pre–FU | 0.00 (0.00) | [-0.01, 0.01] | .888 | 1.000 |
| Cumulative training time | 3.83 | 13.55 | Pre–Post | 0.00 (0.00) | [-0.01, 0.00] | .377 | 1.000 |
| | | | Pre–FU | -0.01 (0.00) | [-0.01, 0.00] | .145 | 1.000 |
| Lesion load, diameter of sphere | 2.84 | 12.46 | Pre–Post | 0.00 (0.00) | [-0.01, 0.01] | .543 | 1.000 |
| | | | Pre–FU | 0.01 (0.00) | [0.00, 0.02] | .117 | 1.000 |
| Salience/Ventral Attention NDS, log | 0.29 | 9.92 | Pre–Post | 0.01 (0.00) | [0.00, 0.02] | .034 | .526 |
| | | | Pre–FU | 0.01 (0.00) | [0.00, 0.02] | .060 | .961 |

| Outcome / Moderator | Delta AIC | Delta BIC | Contrast | $b$ (SE) | 95% CI | $P_{uncorr}$ | $P_{Holm}$ |
|---|---|---|---|---|---|---|---|
| Dorsal Attention NDS, log | 5.69 | 15.32 | Pre–Post | 0.00 (0.00) | [-0.01, 0.01] | .771 | 1.000 |
| | | | Pre–FU | 0.00 (0.00) | [-0.01, 0.01] | .969 | 1.000 |
| Control NDS, log | 2.15 | 11.78 | Pre–Post | 0.00 (0.00) | [-0.01, 0.01] | .448 | 1.000 |
| | | | Pre–FU | 0.01 (0.00) | [0.00, 0.01] | .234 | 1.000 |
| Default Mode NDS, log | 1.66 | 11.29 | Pre–Post | 0.01 (0.00) | [0.00, 0.01] | .170 | 1.000 |
| | | | Pre–FU | 0.01 (0.00) | [0.00, 0.02] | .077 | 1.000 |
| Somatomotor NDS, log | 2.13 | 11.76 | Pre–Post | 0.01 (0.00) | [0.00, 0.02] | .063 | .884 |
| | | | Pre–FU | 0.01 (0.00) | [0.00, 0.01] | .205 | 1.000 |
| Globus Pallidus NDS, log | 4.43 | 14.06 | Pre–Post | 0.00 (0.00) | [-0.01, 0.01] | .475 | 1.000 |
| | | | Pre–FU | 0.00 (0.00) | [0.00, 0.01] | .301 | 1.000 |
| Thalamus NDS, log | 5.67 | 15.30 | Pre–Post | 0.00 (0.00) | [-0.01, 0.01] | .920 | 1.000 |
| | | | Pre–FU | 0.00 (0.00) | [-0.01, 0.01] | .961 | 1.000 |
| Putamen NDS, log | 4.34 | 13.96 | Pre–Post | 0.00 (0.00) | [0.00, 0.01] | .393 | 1.000 |
| | | | Pre–FU | 0.01 (0.00) | [0.00, 0.01] | .243 | 1.000 |
| Caudate NDS, log | 4.72 | 14.35 | Pre–Post | 0.00 (0.00) | [-0.01, 0.01] | .505 | 1.000 |
| | | | Pre–FU | 0.00 (0.00) | [0.00, 0.01] | .378 | 1.000 |

All moderators were z-standardized. The regression coefficients, standard errors, 95% confidence intervals and $P$ values refer to the moderator × contrast interactions and represent the difference in change associated with a 1-SD increase in the respective moderator. Both interaction contrasts were estimated simultaneously in each model. ΔAIC and ΔBIC were calculated as the fit index of the moderator model minus that of the corresponding base model without the moderator; negative values indicate better fit of the moderator model. Holm-adjusted $P$ values were calculated across moderators separately for each outcome and contrast. AIC = Akaike information criterion; ANT = Attention Network Test; BAT = Beat Alignment Test; BIC = Bayesian information criterion; CI = confidence interval; CV = coefficient of variation; FU = follow-up; Gold-MSI = Goldsmiths Musical Sophistication Index; ITI = inter-tap interval; SE = standard error; TAP = Test of Attentional Performance; TMT = Trail Making Test; WMS-R = Wechsler Memory Scale–Revised. *$P < 0.05$; **$P < .0$
